# Targeted proteomics uncovers biological processes and prognostic biomarkers for mortality in Moroccan newborns and young infants with suspected severe infection

**DOI:** 10.64898/2026.12.30.26371772

**Authors:** Chaymae El Abbass, Dan Ouchi, Pasquale Pellegrini, Ilham Elouardighi, Imane Zizi, Najat Amalik, Lamya El Laziji, Sobha El Ftouh, Rachid Babi, Khalid Bounagua, Nouhayla Bouali, Sara Ajanovic, Sara Arias, Cristina Garcia-Mauriño, Fio Vialard, David Torres-Fernandez, Pere Millat-Martinez, Andrea Alemany, Rosauro Varo, Alfons Jiménez, Marta Vidal, Ruth Aguilar, Gemma Moncunill, Carlota Dobaño, Houssain Tligui, Quique Bassat, Amina Barkat, Bàrbara Baro

**Author notes:** Corresponding author: Bàrbara Baro, PhD, Prof. Barcelona Institute for Global Health (ISGlobal), Rosselló 132, 5-2, 08036 Barcelona, Spain. Pediatric Infectious Diseases and Immunodeficiencies Unit, Children’s Hospital, Vall d’Hebron Barcelona Hospital Campus, Barcelona, Spain; and Infection and Immunity in Pediatric Patients, Vall d’Hebron Research Institute, Barcelona, Spain (Sara Ajanovic). Pediatric, Infectious and Tropical Diseases Department, La Paz University Hospital, La Paz Research Institute (IdiPAZ), Paseo de La Castellana 261, 28046, Madrid, Spain (Rosauro Varo).

## Abstract

Early identification of neonates at risk of severe infectious disease can improve survival, but biological mechanisms underlying severity remain poorly understood and hinder the development of robust risk-stratification tools, particularly in low-resource settings. Using Olink targeted proteomics, we investigated serum and cerebrospinal fluid (CSF) protein signatures associated with mortality in 96 hospitalised neonates with suspected severe infection in Morocco. We confirmed immune activation as a key biological process linked to mortality in neonates. Many serum biomarkers related to immune activation and neuronal damage showed an independent association with death after adjusting for birth weight, unlike many of those found in CSF. The serum proteins with the highest discriminatory capacity for mortality were NEFL (AUC=0.95; 95%CI 0.90-1), KRT19 (AUC=0.94; 95%CI 0.89-0.99), IL12 (AUC=0.92; 95%CI 0.85-0.98), and AREG (AUC=0.92; 95%CI 0.84-1), while in CSF, among the proteins whose association with death remained after adjustment, the best performing were NEFL (AUC=0.78; 95%CI 0.62-0.93), GM-CSF-R-alpha (AUC=0.78; 95%CI 0.60-0.95), and BMP4 (AUC=0.74; 95%CI 0.55-0.94). Our findings identify candidate host-response and neuronal injury biomarkers to guide downstream studies and contribute to the development of enhanced risk-stratification tools for neonates.

**Highlights:**

- Elevated immune and neuronal proteins in serum and CSF associated with death
- Serum proteins were associated with in-hospital death independently of birth weight
- Serum NEFL, KRT19, IL12, and AREG showed the highest discriminatory capacity
- NEFL is a promising prognostic biomarker for mortality in both serum and CSF

## Introduction

Approximately 2.3 million neonates die each year, representing nearly half of all deaths in children under 5 years (1). This mortality burden is disproportionately concentrated in low- and middle-income countries (LMICs) (2). Severe neonatal infections, including bacterial sepsis, meningitis, and pneumonia, account for 24–40% of neonatal deaths and can cause short- and long-term complications (3). An estimated 1.3–3.9 million neonatal sepsis episodes occur annually, resulting in 400,000–700,000 deaths, mostly in Africa (4).

Symptom-based clinical algorithms, such as the Integrated Management of Childhood Illness (IMCI) guidelines and their neonatal adaptations (5, 6), were developed to support the empirical diagnosis and treatment of common childhood and neonatal diseases. Although these guidelines have contributed to saving millions of lives (7), they have also shown variable quality, effectiveness, and impact (8). Their overreliance on clinical signs and symptoms, which have inherently poor diagnostic accuracy and specificity, particularly in neonates and young infants, is problematic (9). Notably, diagnostic overlap among most causes of severe disease in newborns and young infants further complicates the initial clinical evaluation. Furthermore, poor guideline adherence and staff training contribute to suboptimal management of severe neonatal disease (10, 11). Yet 84% of infection-related neonatal deaths could be prevented with early diagnosis and timely treatment (12). Objective prognostic tools are therefore needed to guide initial management and prioritise scarce high-value therapeutics, particularly in LMICs.

Host biomarkers may offer significant prognostic value, potentially enabling the development of rapid, affordable point-of-care tests for enhanced risk-stratification Current guidelines recommend a proactive screening approach in suspected severe neonatal infections, including a full blood cell count; blood, urine and CSF cultures; and assessment of C-reactive protein (CRP) and procalcitonin (PCT) blood levels, alongside clinical assessment (13). To date, biomarker research in neonates and young infants has largely focused on sepsis diagnosis and antibiotic stewardship, identifying CRP, PCT and promising candidates such as soluble triggering receptor expressed on myeloid cells 1 (sTREM1), interleukin 6 (IL6), interferon gamma-induced protein 10 (IP10), adrenomedullin, and presepsin (14–22). However, their clinical implementation has been hindered by variable accuracy (18, 19, 23, 24), lack of robust decision thresholds (25–28), and limited availability of affordable assays in LMICs.

Research focusing on prognostic biomarkers to identify neonates and young infants at risk of severe disease and death remains even scarcer. In preterm neonates with suspected late-onset sepsis, higher IL6 and PCT concentrations independently predicted 7-day mortality and the need for inotropic support, whereas CRP showed limited prognostic value (29). Other biomarkers such as angiopoietin 2 (Angpt2), IL10, RANTES, IL8, and sTREM1 have shown promise in predicting severe outcomes (30–35), including in the context of suspected severe disease beyond confirmed bacterial sepsis. However, most studies have assessed individual biomarkers, and the pathways and protein signatures associated with mortality remain poorly understood. Moreover, although blood and CSF are routinely collected in suspected severe neonatal infection, the prognostic potential of CSF biomarkers remains largely unexplored.

Here, we build on the existing evidence from older children that immune activation is associated with progression to severe disease, with some of its mediators proposed as promising “pathogen-agnostic” prognostic biomarkers of particular interest for LMICs (36–41). Using targeted proteomics, we investigated whether immune response, as well as neuronal damage and inflammation, are biological processes associated with death in neonates with suspected severe infection. We identified serum and CSF protein signatures and candidate biomarkers of death to guide further studies and the development of risk-stratification tools.

## Methods

### Study Design

This is a secondary analysis of the UNITED-Meningitis study, a prospective multi-country cohort that assessed the safety and accuracy of a novel non-invasive device for screening for meningitis in neonates and young infants (42). This sub-study is restricted to participants enrolled at the National Reference Centre for Neonatology and Nutrition of the Children’s Hospital, Ibn Sina University Hospital Centre, Rabat, Morocco, who had serum and/or CSF samples available for biomarker analysis. Recruitment was conducted between 17^th^ March 2022 and 10^th^ January 2024. We included all participants with paired serum and CSF samples (n=81), plus 7 with only serum and 8 with only CSF who died or required reanimation.

### Ethics

The study was approved in Spain by the ethics committees of Hospital Clínic de Barcelona (HCB/2022/0300) and HULP (5183) and by the Spanish Agency of Medicines and Medical Devices (AEMPS 711/18/EC; EU Regulation 2017/745), and in Morocco by the Biomedical Research Ethics Committee of Mohammed V University in Rabat (CERB, C70-20) and the Directorate of Medicines and Pharmacy (N°01 RB/DMP/18/AIC). The protocol included the collection of additional serum and CSF for biomarker analysis. Written informed consent was obtained from parents or legal guardians.

### Study population and endpoint

Eligible participants were hospitalised neonates and young infants with suspected serious bacterial infection (SBI) and a clinical indication for lumbar puncture, defined by neurological symptoms, or increased inflammatory marker (CRP≥20 mg/L). Patients with central nervous system malformations or with conditions contraindicating lumbar puncture were excluded. Samples were collected at enrolment, after indication for lumbar puncture. Patients were managed according to local standard-of-care guidelines.

The study primary endpoint was death during hospitalisation.

### Clinical and Laboratory Evaluation

All data were prospectively collected using standardised electronic case report forms, including baseline perinatal and clinical characteristics, lumbar puncture-related variables, laboratory results, and clinical outcomes from admission to discharge. Preterm neonates were defined as born at 36 weeks of pregnancy or earlier. Very low birth weight was defined as a birth weight ≤1500 grams. Blood and CSF samples were collected at baseline for clinical assessment and for biomarker quantification. CSF was used for biochemistry and multiplex PCR testing for meningitis pathogens, cell count (with correction for traumatic taps) for assessing likelihood of meningitis, Gram staining, and bacterial culture. Blood was used for Gram staining, automated microbial growth monitoring, subsequent antibiotic susceptibility testing; biochemistry; and quantification of CRP. Following these initial clinical procedures, CSF and serum samples were aliquoted and stored at -80°C for this secondary analysis. CRP was quantified at screening for eligibility and at the time of serum and CSF collection. Elevated serum CRP was defined as a CRP ≥ 10 mg/L.

Positive microbiological results in CSF (bacterial growth or pathogen detection with molecular diagnostic techniques) were indicative of a confirmed meningitis case. White blood cells (WBC) count was performed using the Malassez counting chamber and we applied a standard correction formula in haemolytic punctures by reducing one WBC for each 1,000 red blood cells (RBC). Samples with ≥100,000 RBC were excluded from the analysis. The positivity threshold for probable meningitis was established at a WBC count in CSF of 30 or more WBC/mm3, in line with the parent study protocol.

Positive microbiological results in blood were indicative of a confirmed sepsis case. Patients with no confirmed sepsis but presenting with clinical shock, fever (≥37.5°C), seizures, desaturation (SpO□ ≤90%), hypotension, tachycardia (>170 bpm), bradycardia (<100 bpm), apnoea, prolonged capillary refill time (>3 seconds), hypotonia, or somnolence/unconsciousness were considered high-likelihood of sepsis.

### Olink proteomic analysis

Olink proteomic analysis was performed at the ISGlobal Immune Response and Biomarkers core facility (Spain). Following manufacturer’s instructions, we used 1 uL of either serum or CSF sample for each Olink Target 96 panel: immune response (ref. 95320), neurology (ref. 95801), neuro exploratory (ref. 95391), containing a total of 276 proteins. Olink uses the proximity extension assay (PEA), in which pairs of oligonucleotide-labelled antibodies bind each target protein, generating a unique DNA barcode quantified by qPCR. Results are delivered in NPX (Normalized Protein eXpression), a relative quantification unit on a log2 scale, where higher NPX value correlates directly with a higher protein concentration.

Only proteins detected in more than 70% of each sample set were selected for further statistical analysis. In selected proteins for analysis, NPX values below the limit of detection (LOD) were replaced by the LOD of the corresponding assay and plate, as indicated by Olink.

### Descriptive statistics

Categorical variables were summarised using absolute frequencies and percentages, while numerical variables were expressed as median (interquartile range [IQR]). Bivariate comparisons between neonates who died and those who survived were conducted using Fisher’s exact tests for categorical variables and Mann-Whitney U tests for numerical variables.

### Identification of differentially expressed proteins

For protein expression data (serum and CSF), median NPX levels of each protein were compared between neonates who died and those who survived in a bivariate analysis using Mann-Whitney U tests, reporting unadjusted p-values and p-values corrected for multiple testing with the false discovery rate (FDR) method. Heatmaps were used to visualise differentially expressed proteins (those with unadjusted p<0.05 in serum and CSF) across outcome groups, with default clustering of patients and proteins using ggheatmap from the heatmaply R package (43), with row annotations for clinical covariates (birth weight, meningitis) and mortality. Panel-specific heatmaps were also explored. Partial Least Squares Discriminant Analysis (PLS-DA) modelled mortality against all proteins, stratified by sample type (serum/CSF).

Differential expression was further visualised using a volcano plot showing the difference in median NPX (log2 scale) in biomarker expression on the x-axis and the significance level (expressed as -log10(p-value)) on the y-axis. The p-values used in the volcano plot were the unadjusted p-values from the bivariate analysis, and proteins with p≤0.01 were highlighted.

### Generalised linear models and discriminatory capacity of individual candidate biomarkers

Proteins detected in more than 70% of each sample set and with an unadjusted p<0.05 in the bivariate analysis were entered into an Elastic Net regression model, with hyperparameters tuned by cross-validation, to identify biomarkers associated with death, selecting those with a non-zero coefficient. Generalised linear models (GLM) were then used to estimate crude odds ratios (ORs) per 1 standard deviation (SD) increase in protein levels, with 95% confidence intervals (CIs), and ORs adjusted for sex, and for sex and birth weight as a continuous variable.

Unadjusted discriminatory capacity for mortality of each protein was explored using the Area Under the Receiver Operating Characteristic Curve (AUC) and confidence intervals. All analyses were performed in R (version 4.3.1) and RStudio (version 2024.04.1).

## Results

### Study population characteristics

This study included 96 neonates hospitalised with suspected severe infection, who had undergone a lumbar puncture, and for whom serum and/or CSF samples were available. Of these, 81 patients had paired serum and CSF samples. The baseline demographic and clinical characteristics of the study population are summarised in Table 1. Almost half (45/96, 46.9%) of the participants were recruited within the first 72 h of life, 60/96 (62.5%) were male, and 8/96 (8.3%) had a very low birth weight.

**Table 1.** Characteristics of the study population according to the primary outcome (in-hospital death).

| **Characteristics<br>N (%) or median [IQR]<sup>a</sup>** | **Total<br>(n = 96)** | **Alive<br>(n = 85)** | **Death<br>(n = 11)** | **p-value<sup>b</sup>** |
|---|---|---|---|---|
| **Baseline demographics and risk factors** |  |  |  |  |
| Gestational age, weeks | 39.00 [38.00, 40.00] | 39.00 [39.00, 40.00] | 34.00 [30.00, 39.50] | **0.030** |
| Age at enrolment, days | 3.4 [2.4, 13.8] | 2.5 [1.6, 13.5] | 10.4 [6.9, 18.0] | **0.005** |
| Age ≤72 hours | 45 (46.9) | 45 (52.9) | 0 (0.0) | **<0.001** |
| Age >28 days | 11 (11.5) | 9 (10.6) | 2 (18.2) | 0.61 |
| Weight at birth, grams | 3100.00 [2575.00, 3617.50] | 3200.00 [2665.00, 3650.00] | 1700.00 [1312.50, 2270.00] | **<0.001** |
| Very low birth weight (≤1,500 grams) | 8 (8.3) | 4 (4.7) | 4 (36.4) | **0.005** |
| Sex, female | 36 (37.5) | 29 (34.1) | 7 (63.6) | 0.095 |
| Antibiotic treatment before enrolment | 92 (95.8) | 81 (95.3) | 11 (100.0) | 1.000 |
| Days of antibiotic treatment before enrolment | 2.00 [1.00, 2.00] | 2.00 [1.00, 2.00] | 2.00 [1.00, 2.00] | 0.952 |
| Elevated serum CRP (≥ 10 mg/L) | 84 (87.5) | 76 (89.4) | 8 (72.7) | 0.138 |
| **Clinical diagnoses** |  |  |  |  |
| Meningitis | 28 (29.2) | 25 (29.4) | 3 (27.3) | 1.000 |
| Sepsis | 78 (81.2) | 70 (82.4) | 8 (72.7) | 0.427 |
| Perinatal asphyxia (secondary diagnosis) | 15 (15.6) | 12 (14.1) | 3 (27.3) | 0.370 |
| High likelihood of sepsis<sup>c</sup> | 45 (46.9) | 34 (40.0) | 11 (100.0) | **<0.001** |
| **Microbiology results** |  |  |  |  |
| Probable or laboratory-confirmed meningitis<sup>d</sup> | 28 (29.2) | 25 (29.4) | 3 (27.3) | 1.000 |
| Elevated CSF WBC count<sup>e</sup> | 15 (15.6) | 13 (15.3) | 2 (18.2) | 0.681 |
| Microbiologically confirmed meningitis<sup>f</sup> | 16 (16.7) | 15 (17.6) | 1 (9.1) | 0.772 |
| Microbiologically confirmed sepsis<sup>f</sup> | 8 (8.3) | 7 (8.2) | 1 (9.1) | 0.550 |
| Blood culture<sup>g</sup> |  |  |  | 1.000 |
| Positive | 8 (8.4) | 7 (8.3) | 1 (9.1) |  |
| Contaminated | 14 (14.7) | 13 (15.5) | 1 (9.1) |  |
| **Outcome details** |  |  |  |  |
| Length of hospital stay, days<sup>h</sup> | 4.00 [3.00, 7.25] | 4.00 [3.00, 7.00] | 11.00 [8.00, 35.00] | **0.001** |
| Days from enrolment to death | 5.04 [2.06, 17.49] |  | 5.04 [2.06, 17.49] |  |

<sup>a</sup> Data are frequency (per cent) or median [interquartile range], as appropriate.
<sup>b</sup> Categorical variables were compared with Fisher's exact test; continuous variables with the Mann-Whitney U test. For blood culture, a single p-value is given for the comparison across the three categories. P-values below 0.05 are shown in bold.
<sup>c</sup> High likelihood of sepsis defined based on the presence of clinical shock, fever (≥37.5°C), seizures, desaturation (SpO□ ≤90%), hypotension, tachycardia (>170 bpm), bradycardia (<100 bpm), apnoea, prolonged capillary refill time (>3 seconds), hypotonia, or somnolence/unconsciousness.
<sup>d</sup> Probable or laboratory-confirmed meningitis defined as CSF WBC count ≥30 WBC/mm<sup>3</sup> and/or positive microbiological results in CSF (bacterial growth or pathogen detection with molecular diagnostic techniques).
<sup>e</sup> Elevated CSF white blood cell count defined as ≥30 WBC/mm<sup>3</sup>, after correction for red blood cells in haemolytic punctures.
<sup>f</sup> Bacterial growth or pathogen detection with molecular diagnostic techniques in CSF (meningitis) or blood (sepsis).
<sup>g</sup> Blood culture result missing for one neonate (n=95).
<sup>h</sup> Length of hospital stay missing for two neonates.
IQR, interquartile range; CRP, C-reactive protein; CSF, cerebrospinal fluid; WBC, white blood cells.

Most participants were clinically diagnosed with sepsis (78/96, 81.2%), although only 45/96 (46.9%) met the criteria for a high likelihood of sepsis and only 8/95 (8.4%) had haemoculture-confirmed infection. Meningitis was clinically diagnosed in 28/96 (29.2%) of the participants, all of whom had probable or laboratory-confirmed meningitis. Of all participants, 16/96 (16.7%) had microbiologically confirmed meningitis (bacterial growth or molecular pathogen detection in CSF), whereas 15/96 (15.6%) had an elevated CSF WBC count, consistent with probable meningitis. Perinatal asphyxia was reported in 15/96 (15.6%) of the participants. Most participants (92/96, 95.8%) received antibiotics before enrolment and sample collection, with a median of 2 days of treatment [IQR 1-2]. CRP was elevated (≥10 mg/L) in 84/96 (87.5%) of the participants.

A total of 11 participants (11.5%) died during hospitalisation, 9 in the serum sample set and 9 in the CSF sample set. Neonates who died showed a lower birth weight and had a longer duration of hospitalisation than those who survived (Table 1). Those who died were also older at enrolment (none was recruited within the first 72 h of life) and had a lower gestational age. While the prevalence of clinically diagnosed sepsis and meningitis was similar in both groups, all of those who died had high likelihood of sepsis compared to 40.0% of those who survived. Elevated CRP was similar across outcome groups.

### Protein expression signatures related to mortality in serum and CSF

Of the 276 immune response and neurology-related proteins measured across the three Olink panels, 271 were detected in more than 70% of serum samples and were retained for downstream analyses, compared with 212 in CSF. Excluded proteins from analysis are listed in Supplementary Table 1. There was no difference in the number of undetectable proteins per patient between neonates who died and those who survived, regardless of the sample type.

We first compared median protein levels at recruitment between neonates who died and those who survived using a bivariate analysis (Supplementary Table 2). In serum, 114 of the 271 proteins analysed showed evidence of different levels between neonates who died and those who survived (unadjusted p<0.05), and for 59 of them this evidence persisted after correction for multiple testing (FDR<0.05). In CSF, the evidence was weaker: 27 of the 212 proteins analysed showed differences in levels (unadjusted p<0.05), but none persisted after correction for multiple testing.

Hierarchical clustering of differentially expressed serum proteins in the unadjusted analysis revealed three distinct proteomic signatures, reflecting progressively higher protein expression (Figure 1A): one cluster comprising five of the nine deceased neonates and no survivors, showing the highest protein levels; a second, larger cluster including the remaining four deceased neonates together with several survivors, showing intermediate levels; and a third comprising only survivors and showing the lowest protein levels. Neonates did not cluster according to birth weight, suggesting that these proteomic signatures associated with mortality were not driven by very low birth weight. Neonates with meningitis were distributed across all three clusters, although half of them (13/24) were in the survivor-only cluster. We found a similar pattern when the immune response and neurological panels were analysed separately, although clustering was less distinct (Supplementary Figure 1).

**Figure 1.**
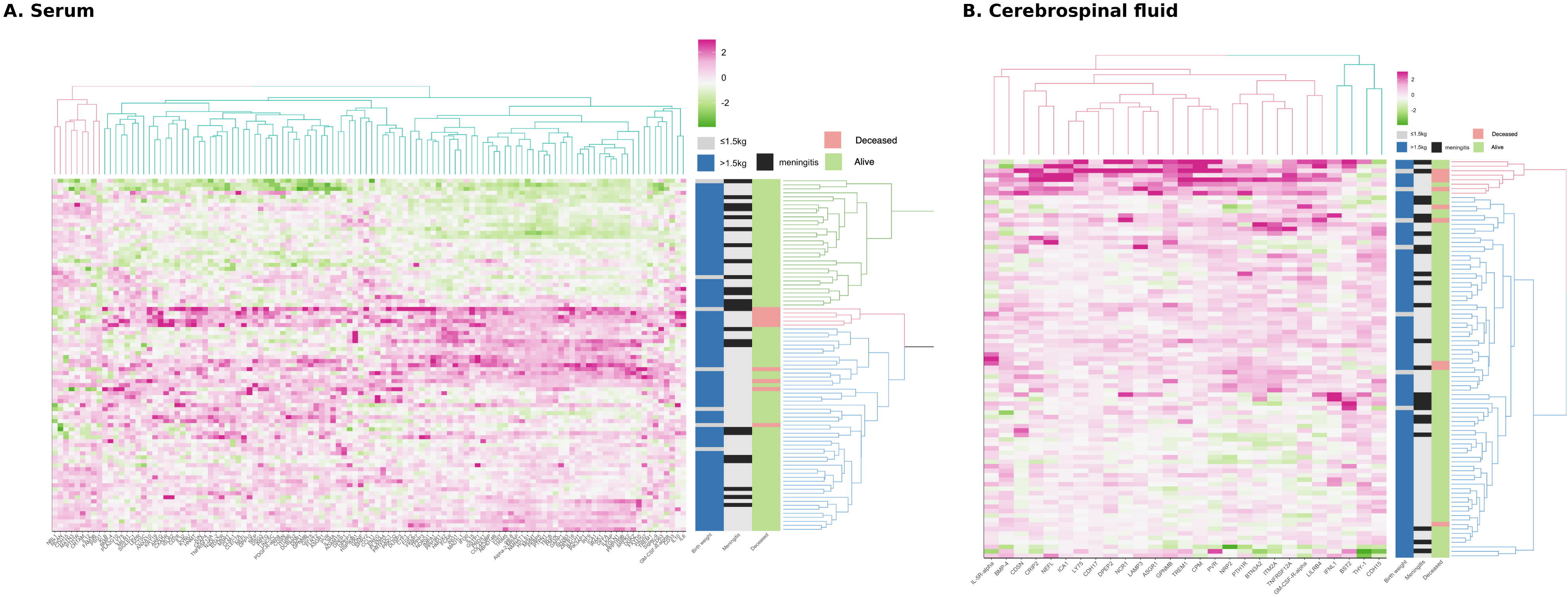
Protein expression signatures related to mortality in serum and cerebrospinal fluid. Heatmaps of proteins differentially expressed between outcome groups (unadjusted p < 0.05) in (A) serum and (B) CSF. Colours represent relative protein expression, from lower (green) to higher (pink). Annotation bars indicate birth weight (≤1.5 kg or >1.5 kg), meningitis, and outcome (deceased or alive). Samples and proteins were ordered by hierarchical clustering.

In contrast to serum, differentially expressed CSF proteins showed less distinct clustering by outcome, with four of the nine deceased neonates clustering together with four survivors and showing the highest protein levels, while the remaining five were distributed among survivors (Figure 1B). Unlike in serum, where neonates with meningitis tended to have lower protein levels, some CSF proteins appeared elevated also in survivors with meningitis. Clustering by panel was similarly modest (Supplementary Figure 2).

In a complementary approach, we used PLS-DA to evaluate whether protein levels at recruitment could distinguish patients who died from those who survived (Figure 2). PLS-DA of serum samples showed clear separation of the two groups, with most deceased patients clustering together, whereas separation was less pronounced in CSF.

**Figure 2.**
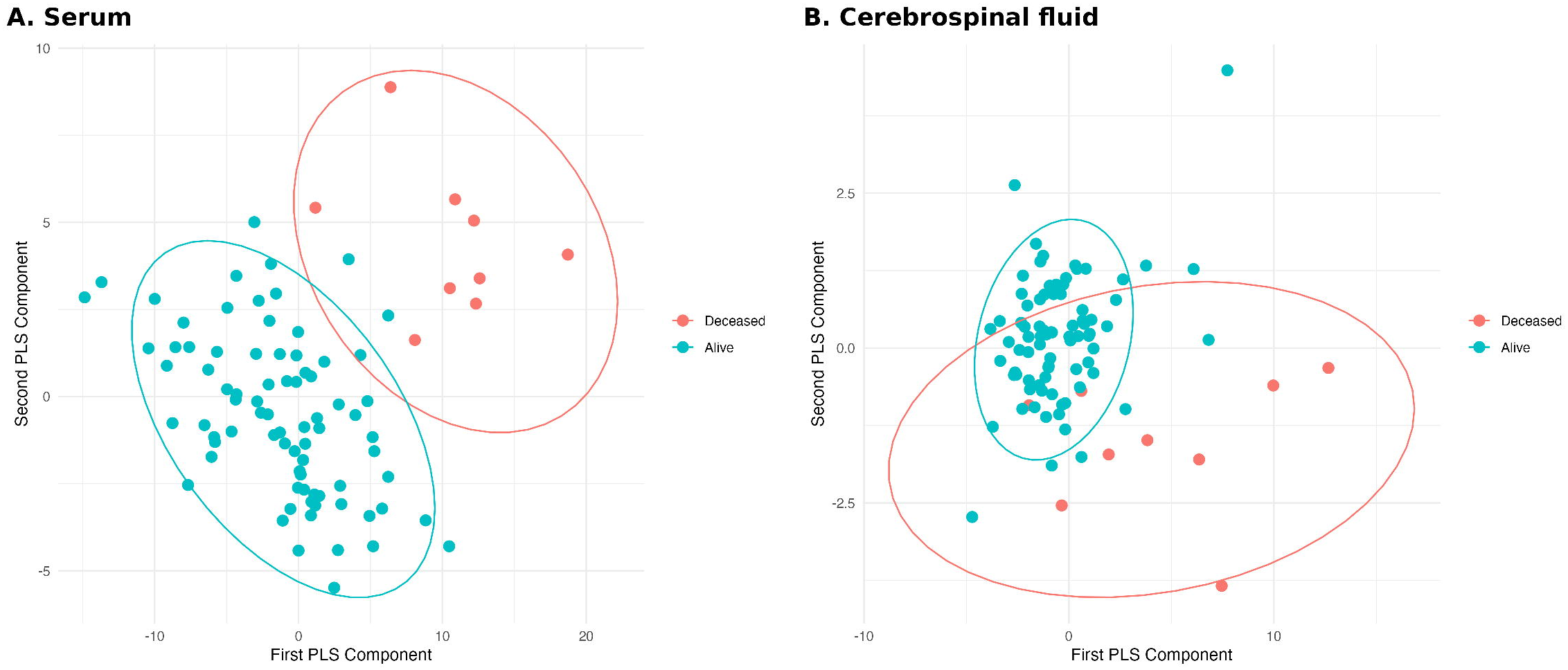
Partial least squares discriminant analysis (PLS-DA) of protein profiles according to mortality in serum and cerebrospinal fluid. PLS-DA score plots for (A) serum (n = 88; 9 deceased, 79 alive) and (B) CSF (n = 89; 9 deceased, 80 alive). A single model was fitted for each sample type, including all proteins analysed from the three protein panels combined (immune response, neurology and neuro-exploratory). Each point represents one sample, coloured by outcome (deceased, red; alive, teal). The x- and y-axes represent the first and second PLS components, respectively.

Finally, we analysed the effect size, defined as the difference in median NPX (log2 scale) between neonates who died and those who survived (Figure 3), to identify differentially expressed proteins that could be technically more feasible to measure. In serum, 12 proteins showed more than a 4-fold difference in protein levels (median NPX difference >2) with p<0.01: NEFL, IL10, KRT19, ZBTB16, FCAR, PMVK, HNMT, NMNAT1, AREG and MAD1L1, which were increased in neonates who died, and PSG1 and IL12, which were decreased. ING1, IL6, SRPK2 and PRDX1 showed a similar effect size with weaker evidence (p<0.05). In contrast, the only CSF protein with more than a 2-fold difference (median NPX difference >1) and p<0.01 was NEFL, while TNFRSF12A, GPNMB, TREM1, LILRB4 and CRIP2 showed a similar effect size with weaker evidence (p<0.05).

**Figure 3.**
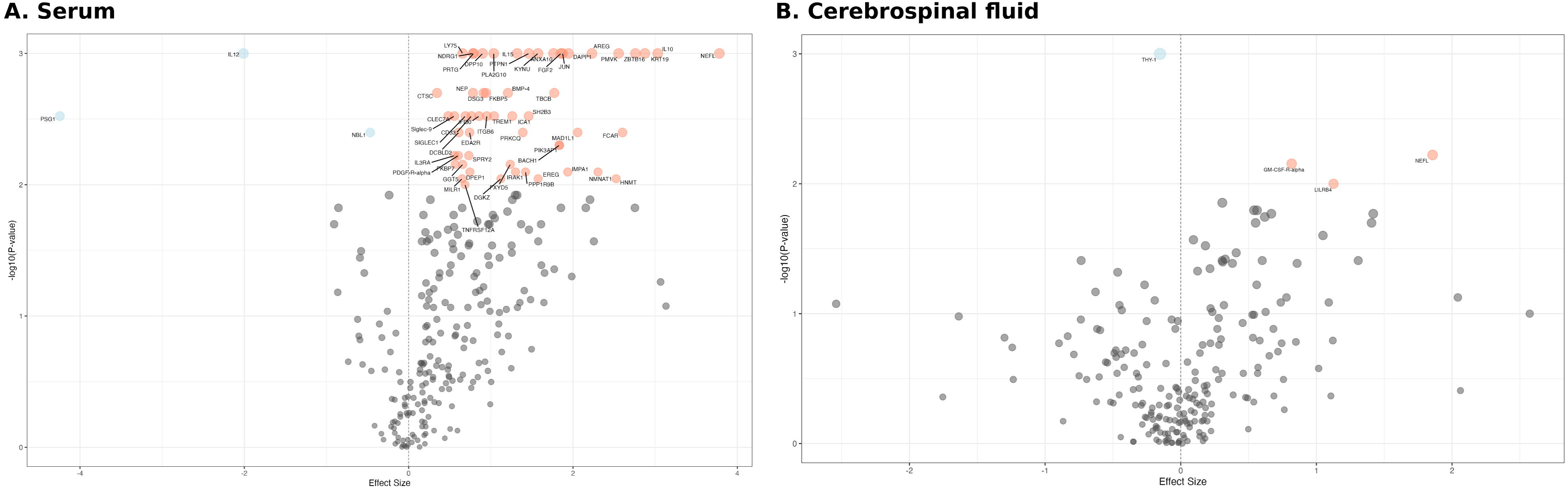
Volcano plots of differentially expressed proteins according to mortality in serum and cerebrospinal fluid (CSF). Volcano plots for (A) serum and (B) CSF. The x-axis shows the difference in median protein levels between deceased and surviving infants, and the y-axis shows the -log10 of the unadjusted p-value from bivariate analysis. Orange and blue points indicate proteins significantly higher and lower, respectively, in deceased than in surviving infants (p ≤ 0.01 in serum and CSF). Grey points indicate non-significant proteins.

### Identification of candidate biomarkers associated with mortality

Next, we wanted to identify the proteins most strongly associated with mortality for further analysis. To do this, the proteins with an unadjusted p<0.05 in the bivariate analysis (114 in serum and 27 in CSF) were entered into an Elastic Net analysis, which combines Lasso and Ridge regression to handle highly correlated datasets. We identified 24 proteins associated with mortality in serum: AREG, NEFL, LY75, ANXA10, KRT19, ZBTB16, DPP10, PRTG, PLA2G10, KYNU, IL15, PMVK, DAPP1, IL10, JUN, HNMT, IMPA1, NDRG1, FGF2, SPRY2, DUSP3, PRKCQ, ISLR2 and IL12; and 14 proteins in CSF: GM-CSF-R-alpha, IL-5R-alpha, NCR1, ICA1, LILRB4, BMP4, CDH17, CRIP2, NEFL, LAMP3, NRP2, CDH15, THY-1, and BST2.

Using logistic regression, we calculated the odds of death for each 1 SD increase in protein levels for the proteins selected by Elastic Net (Figure 4). Odds ratios (ORs) were then adjusted for sex and birth weight as a continuous variable (Table 2). We found strong evidence of increased odds of death for all selected proteins in serum (decreased odds in the case of IL12), also after adjusting for birth weight, suggesting their prognostic value was independent of birth weight. However, confidence intervals were very wide for some proteins after adjustment (e.g., ANXA10, AREG, PMVK, and ZBTB16), reflecting instability of the model with the small number of deaths. In contrast, the evidence of increased odds of death was weaker after adjusting for birth weight for several selected proteins in CSF (i.e., NCR1, LILRB4, LAMP3, IL-5R-alpha, and CDH17), suggesting that birth weight may affect CSF levels of these proteins, whereas CSF levels of CRIP2, GM-CSF-R-alpha, ICA1, NEFL, and BMP4 showed consistent evidence across models.

**Figure 4.**
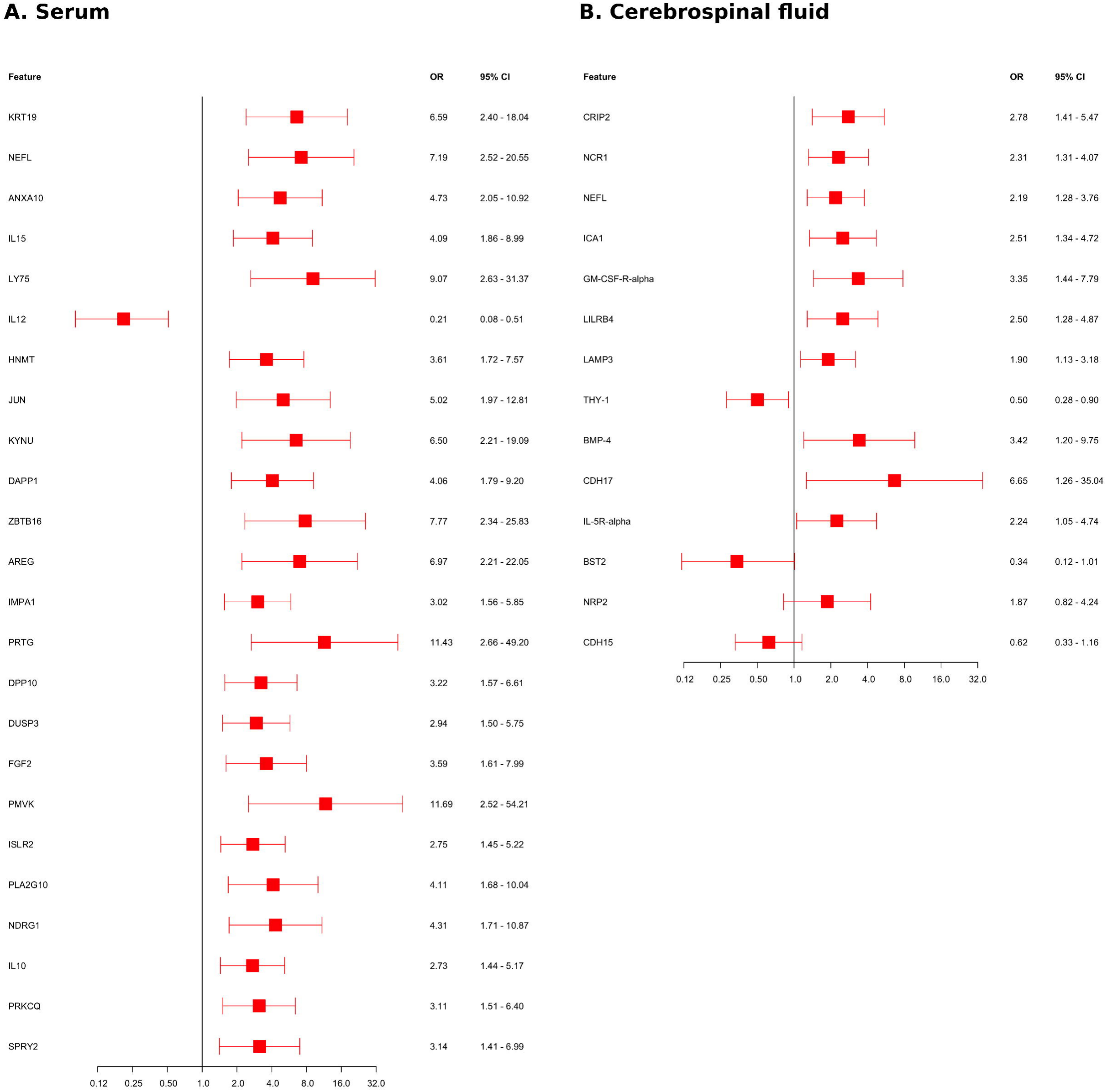
Unadjusted associations between Elastic Net–selected proteins and in-hospital mortality in serum and cerebrospinal fluid. Forest plots show unadjusted odds ratios (ORs) and 95% confidence intervals (CIs) for in-hospital death per 1-SD increase in protein level, estimated by logistic regression in (A) serum (events/total: 9/88) and (B) CSF (events/total: 9/89).

**Table 2.**
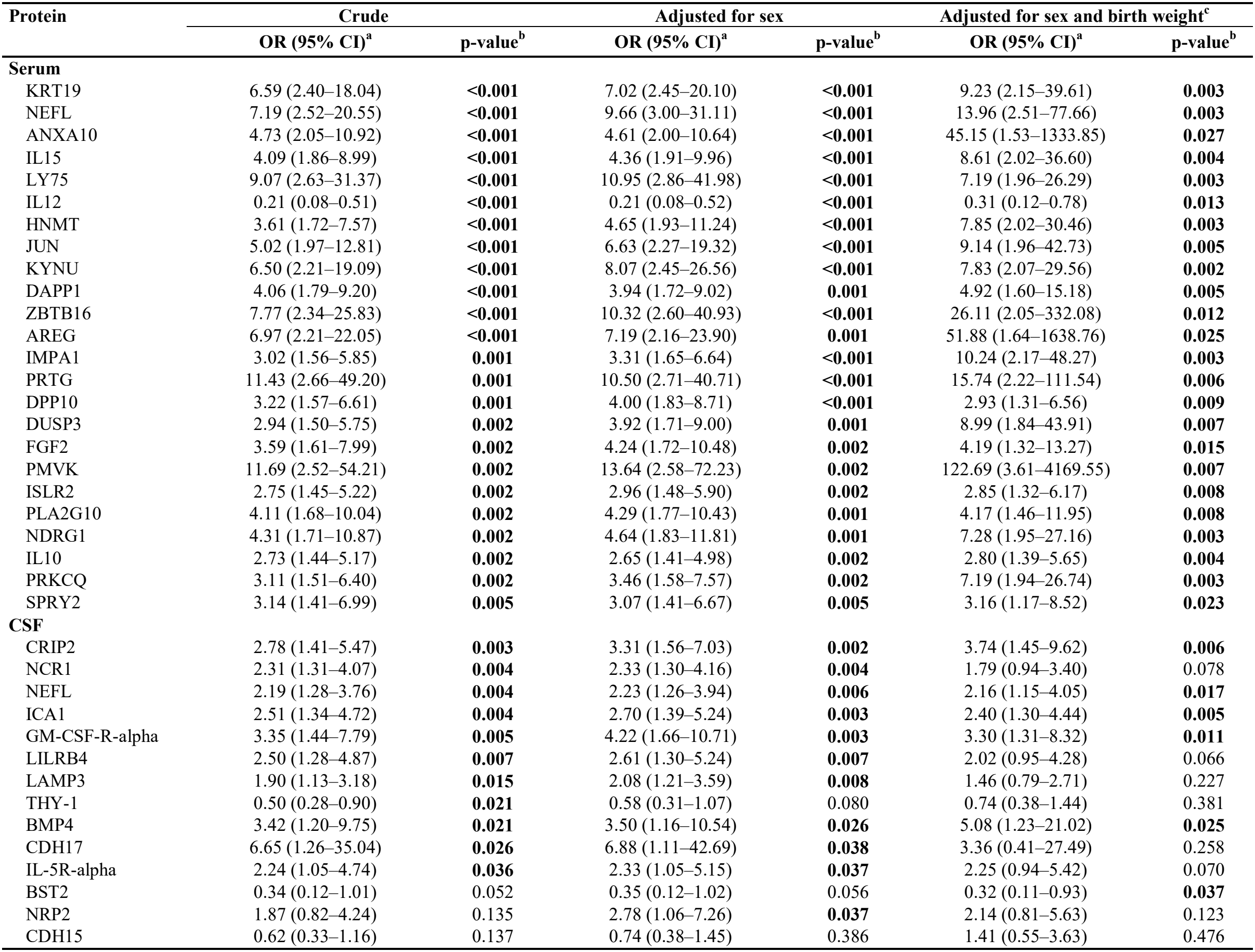
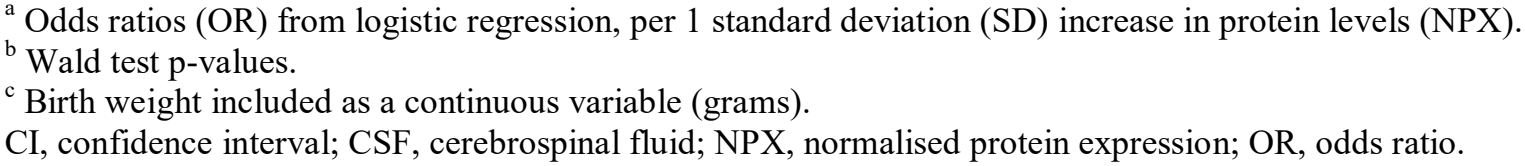
Association between levels of the proteins selected by Elastic Net and in-hospital death, in serum and cerebrospinal fluid.

| **Protein** | **Crude** |  | **Adjusted for sex** |  | **Adjusted for sex and birth weight<sup>c</sup>** |  |
|  | **OR (95% CI)<sup>a</sup>** | **p-value<sup>b</sup>** | **OR (95% CI)<sup>a</sup>** | **p-value<sup>b</sup>** | **OR (95% CI)<sup>a</sup>** | **p-value<sup>b</sup>** |
|---|---|---|---|---|---|---|
| **Serum** |  |  |  |  |  |  |
| KRT19 | 6.59 (2.40–18.04) | **<0.001** | 7.02 (2.45–20.10) | **<0.001** | 9.23 (2.15–39.61) | **0.003** |
| NEFL | 7.19 (2.52–20.55) | **<0.001** | 9.66 (3.00–31.11) | **<0.001** | 13.96 (2.51–77.66) | **0.003** |
| ANXA10 | 4.73 (2.05–10.92) | **<0.001** | 4.61 (2.00–10.64) | **<0.001** | 45.15 (1.53–1333.85) | **0.027** |
| IL15 | 4.09 (1.86–8.99) | **<0.001** | 4.36 (1.91–9.96) | **<0.001** | 8.61 (2.02–36.60) | **0.004** |
| LY75 | 9.07 (2.63–31.37) | **<0.001** | 10.95 (2.86–41.98) | **<0.001** | 7.19 (1.96–26.29) | **0.003** |
| IL12 | 0.21 (0.08–0.51) | **<0.001** | 0.21 (0.08–0.52) | **<0.001** | 0.31 (0.12–0.78) | **0.013** |
| HNMT | 3.61 (1.72–7.57) | **<0.001** | 4.65 (1.93–11.24) | **<0.001** | 7.85 (2.02–30.46) | **0.003** |
| JUN | 5.02 (1.97–12.81) | **<0.001** | 6.63 (2.27–19.32) | **<0.001** | 9.14 (1.96–42.73) | **0.005** |
| KYNU | 6.50 (2.21–19.09) | **<0.001** | 8.07 (2.45–26.56) | **<0.001** | 7.83 (2.07–29.56) | **0.002** |
| DAPP1 | 4.06 (1.79–9.20) | **<0.001** | 3.94 (1.72–9.02) | **0.001** | 4.92 (1.60–15.18) | **0.005** |
| ZBTB16 | 7.77 (2.34–25.83) | **<0.001** | 10.32 (2.60–40.93) | **<0.001** | 26.11 (2.05–332.08) | **0.012** |
| AREG | 6.97 (2.21–22.05) | **<0.001** | 7.19 (2.16–23.90) | **0.001** | 51.88 (1.64–1638.76) | **0.025** |
| IMPA1 | 3.02 (1.56–5.85) | **0.001** | 3.31 (1.65–6.64) | **<0.001** | 10.24 (2.17–48.27) | **0.003** |
| PRTG | 11.43 (2.66–49.20) | **0.001** | 10.50 (2.71–40.71) | **<0.001** | 15.74 (2.22–111.54) | **0.006** |
| DPP10 | 3.22 (1.57–6.61) | **0.001** | 4.00 (1.83–8.71) | **<0.001** | 2.93 (1.31–6.56) | **0.009** |
| DUSP3 | 2.94 (1.50–5.75) | **0.002** | 3.92 (1.71–9.00) | **0.001** | 8.99 (1.84–43.91) | **0.007** |
| FGF2 | 3.59 (1.61–7.99) | **0.002** | 4.24 (1.72–10.48) | **0.002** | 4.19 (1.32–13.27) | **0.015** |
| PMVK | 11.69 (2.52–54.21) | **0.002** | 13.64 (2.58–72.23) | **0.002** | 122.69 (3.61–4169.55) | **0.007** |
| ISLR2 | 2.75 (1.45–5.22) | **0.002** | 2.96 (1.48–5.90) | **0.002** | 2.85 (1.32–6.17) | **0.008** |
| PLA2G10 | 4.11 (1.68–10.04) | **0.002** | 4.29 (1.77–10.43) | **0.001** | 4.17 (1.46–11.95) | **0.008** |
| NDRG1 | 4.31 (1.71–10.87) | **0.002** | 4.64 (1.83–11.81) | **0.001** | 7.28 (1.95–27.16) | **0.003** |
| IL10 | 2.73 (1.44–5.17) | **0.002** | 2.65 (1.41–4.98) | **0.002** | 2.80 (1.39–5.65) | **0.004** |
| PRKCQ | 3.11 (1.51–6.40) | **0.002** | 3.46 (1.58–7.57) | **0.002** | 7.19 (1.94–26.74) | **0.003** |
| SPRY2 | 3.14 (1.41–6.99) | **0.005** | 3.07 (1.41–6.67) | **0.005** | 3.16 (1.17–8.52) | **0.023** |
| **CSF** |  |  |  |  |  |  |
| CRIP2 | 2.78 (1.41–5.47) | **0.003** | 3.31 (1.56–7.03) | **0.002** | 3.74 (1.45–9.62) | **0.006** |
| NCR1 | 2.31 (1.31–4.07) | **0.004** | 2.33 (1.30–4.16) | **0.004** | 1.79 (0.94–3.40) | 0.078 |
| NEFL | 2.19 (1.28–3.76) | **0.004** | 2.23 (1.26–3.94) | **0.006** | 2.16 (1.15–4.05) | **0.017** |
| ICA1 | 2.51 (1.34–4.72) | **0.004** | 2.70 (1.39–5.24) | **0.003** | 2.40 (1.30–4.44) | **0.005** |
| GM-CSF-R-alpha | 3.35 (1.44–7.79) | **0.005** | 4.22 (1.66–10.71) | **0.003** | 3.30 (1.31–8.32) | **0.011** |
| LILRB4 | 2.50 (1.28–4.87) | **0.007** | 2.61 (1.30–5.24) | **0.007** | 2.02 (0.95–4.28) | 0.066 |
| LAMP3 | 1.90 (1.13–3.18) | **0.015** | 2.08 (1.21–3.59) | **0.008** | 1.46 (0.79–2.71) | 0.227 |
| THY-1 | 0.50 (0.28–0.90) | **0.021** | 0.58 (0.31–1.07) | 0.080 | 0.74 (0.38–1.44) | 0.381 |
| BMP4 | 3.42 (1.20–9.75) | **0.021** | 3.50 (1.16–10.54) | **0.026** | 5.08 (1.23–21.02) | **0.025** |
| CDH17 | 6.65 (1.26–35.04) | **0.026** | 6.88 (1.11–42.69) | **0.038** | 3.36 (0.41–27.49) | 0.258 |
| IL-5R-alpha | 2.24 (1.05–4.74) | **0.036** | 2.33 (1.05–5.15) | **0.037** | 2.25 (0.94–5.42) | 0.070 |
| BST2 | 0.34 (0.12–1.01) | 0.052 | 0.35 (0.12–1.02) | 0.056 | 0.32 (0.11–0.93) | **0.037** |
| NRP2 | 1.87 (0.82–4.24) | 0.135 | 2.78 (1.06–7.26) | **0.037** | 2.14 (0.81–5.63) | 0.123 |
| CDH15 | 0.62 (0.33–1.16) | 0.137 | 0.74 (0.38–1.45) | 0.386 | 1.41 (0.55–3.63) | 0.476 |

<sup>a</sup> Odds ratios (OR) from logistic regression, per 1 standard deviation (SD) increase in protein levels (NPX).
<sup>b</sup> Wald test p-values.
<sup>c</sup> Birth weight included as a continuous variable (grams).
CI, confidence interval; CSF, cerebrospinal fluid; NPX, normalised protein expression; OR, odds ratio.

### Discriminatory capacity for in-hospital mortality of candidate biomarkers

To further understand the discriminatory capacity of each selected protein to identify neonates who died, we calculated the area under the ROC curve (AUC). Serum levels of NEFL (AUC=0.95; 95%CI 0.90-1), KRT19 (AUC=0.94; 95%CI 0.89-0.99), IL12 (AUC=0.92; 95%CI 0.85-0.98), AREG (AUC=0.92; 95%CI 0.84-1), ZBTB16 (AUC=0.91; 95%CI 0.79-1), and DPP10 (AUC=0.91; 95%CI 0.84-0.98) were the best-performing prognostic biomarkers with an excellent AUC>0.9 (Figure 5). In contrast, discriminatory capacity of selected proteins in CSF was generally lower, with THY-1 (AUC=0.84; 95%CI 0.73-0.95) being the best-performing biomarker.

**Figure 5.**
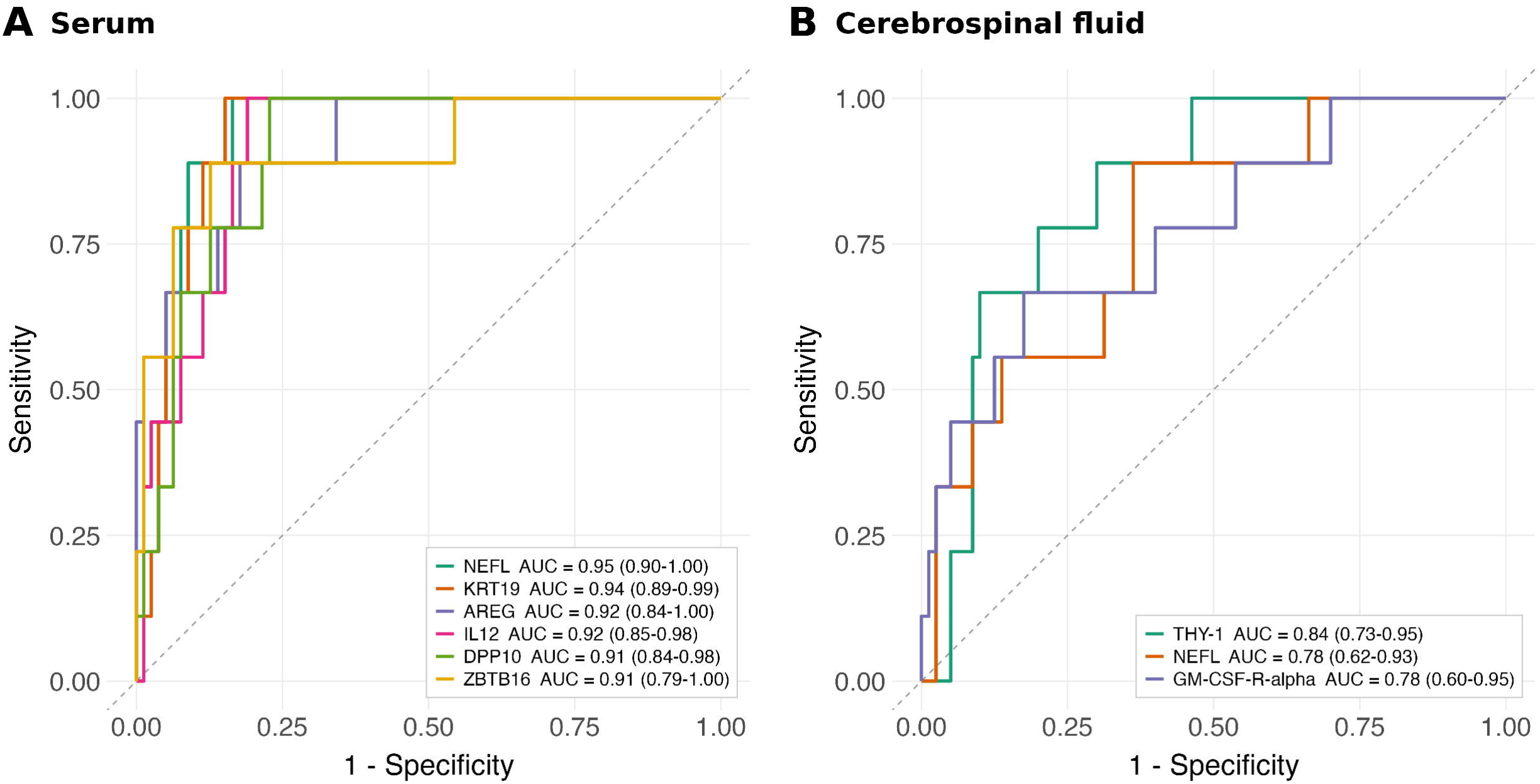
Discriminative performance of selected serum and CSF proteins for in-hospital mortality. Receiver operating characteristic (ROC) curves for predicting in-hospital death. Unadjusted areas under the ROC curve (AUCs) and their 95% CIs are shown in each panel. (A) Serum biomarkers (events/total: 9/88): NEFL, KRT19, IL12, AREG, ZBTB16 and DPP10. (B) CSF biomarkers (events/total: 9/89): THY-1, NEFL and GM-CSF-R-alpha.

Finally, we found that NEFL was the only protein selected by Elastic Net in both serum and CSF samples, with a large effect size, suggesting it could be used as a prognostic biomarker in both sample matrices. We found strong evidence of increased odds of death with increasing NEFL levels in both sample matrices, also after adjusting for birth weight. As described above, serum levels of NEFL had an excellent discriminatory capacity for neonates who died, whereas its CSF levels had good discriminatory capacity (AUC=0.78; 95%CI 0.62-0.93).

## Discussion

Here, we used highly sensitive PEA technology to study the prognostic value of 276 proteins related to immune response and neurological processes for in-hospital mortality in neonates. We measured these proteins in serum and CSF samples from a prospective cohort of 96 neonates with suspected severe infection admitted to a reference hospital in Rabat, Morocco. Serum proteins were strongly associated with death independently of birth weight, with NEFL, KRT19, IL12, and AREG showing the highest discriminatory capacity. In contrast, CSF proteins showed weaker associations, several attenuated after adjusting for birth weight.

A recent study using untargeted proteomic profiling in cord blood samples identified CRP, lipopolysaccharide-binding protein (LBP), and serum amyloid A1 (SAA1) as biomarkers of early-onset neonatal sepsis (44). However, multiplex protein profiling to investigate prognostic biomarkers in neonates remains scarce, with most evidence relying on individual candidates (29, 32, 45). We confirmed the immune response as a major process associated with mortality in neonates with suspected severe infection, alongside proteins related to neurological injury. Our results are consistent with previous work linking specific inflammatory mediators to adverse outcomes in neonatal sepsis (29, 32, 46), and support immune-response profiling as a complementary tool for early risk stratification in neonates.

A few studies have analysed serum and CSF proteins in neonatal and paediatric infections of the central nervous system, mainly to investigate pathophysiology or diagnosis (47–49). To our knowledge, this is among the first studies presenting protein profiles in serum and CSF for risk stratification of severe neonatal infection, together with our recent analysis of selected host-response biomarkers in a larger cohort from the same study (45). Unlike that candidate-based approach, targeted proteomics allowed a broader, discovery-oriented analysis of the two sample types. More proteins were detectable in serum, as expected given the low protein content of CSF. Notably, the most consistent finding across analyses was the superior prognostic performance of serum over CSF proteins, with more differentially expressed proteins after correction for multiple testing, stronger clustering by outcome, higher discriminatory capacity, and associations more robust to adjustment for birth weight.

Indeed, the prognostic value of selected serum proteins was largely independent of birth weight, suggesting added prognostic information in this high-risk group. In contrast, birth weight influenced the performance of several CSF proteins. One possible explanation is an increased permeability of the blood-CSF barrier in neonates with low birth weight, who were more frequent among those who died.

Accordingly, evidence from animal studies demonstrated increased permeability of the blood-CSF barrier in preterm pigs and altered cell junction proteins (50). Clinically, although CSF collection is essential to investigate meningitis during suspected severe infection and could also inform prognosis, our findings favour blood-derived samples, particularly in preterm and low birth weight neonates.

Another key finding in our study was the identification of neurofilament light chain (NEFL) as the best-performing prognostic biomarker in serum, and the only protein selected in both serum and CSF. NEFL is released following neuroaxonal injury and is increasingly recognised as a sensitive marker of neuronal damage in neurological disorders as well as during infection. In children with severe malaria, circulating NEFL concentrations increased over time, particularly in those with neurological manifestations (51). Serum NEFL is also elevated in acute bacterial meningitis, at admission and during follow-up (52). In COVID-19, higher serum and plasma NEFL levels were associated with severity and death (53, 54) and neurological complications (55, 56). In extremely preterm infants, higher circulating NEFL concentrations have been associated with intraventricular haemorrhage and retinopathy of prematurity (57). Our findings suggest that increased NEFL in serum (and, to a lesser extent, CSF) may also identify neonates at greatest risk of death from suspected severe infection of diverse aetiology.

Some serum proteins strongly associated with death, such as ANXA10 and PRTG, have poorly characterised functions and lack readily available immunoassays, which may limit their validation. Others, such as KRT19 (cytokeratin 19) and DPP10, have established biological roles but have been little explored in the context of infection. In contrast, emerging evidence supports the prognostic utility of others. Elevated serum amphiregulin (AREG) was recently associated with in-hospital mortality in critically ill adults with bacterial sepsis, showing excellent discriminatory performance (AUC=0.87, p<0.001) and outperforming the SOFA score (58). Furthermore, ZBTB16 has recently been characterised as a driver of infection severity in *Clostridium difficile* colitis (59).

Increased serum IL15 and decreased IL12 were also strongly associated with death, independently of birth weight. These findings are consistent with evidence that elevated serum IL15 correlates with disease severity in viral bronchiolitis (60), and that impaired IL12 production is associated with increased susceptibility to sepsis and fatal outcomes (61, 62). However, in our previous candidate-based analysis of a larger cohort, higher IL15 in neonates who died did not persist after correction for multiple testing, and IL12p70 did not differ between neonates who died and those who survived(45).

Finally, serum IL6 showed only weak evidence of higher levels in neonates who died and was not selected among the candidate biomarkers, in contrast to a previous study in which it independently predicted 7-day mortality and the need for inotropic support in preterm neonates with suspected late-onset sepsis (29). This discrepancy may be explained by differences in aetiologies, baseline severity and timing of sampling. Elevated CRP was among the criteria for performing lumbar puncture and enrolment in this study, resulting in a relatively severe population with similar CRP levels across outcome groups, likely limiting the prognostic value of acute-phase mediators such as IL6.

This study has several strengths. Participants were prospectively recruited within a well-characterised study with systematic collection of clinical data and samples. Paired serum and CSF allowed the simultaneous analysis of two clinically relevant matrices. Furthermore, highly sensitive targeted proteomics quantified a broad panel of immune and neurological proteins, with greater coverage than candidate-based studies, while maintaining excellent analytical sensitivity for low-abundance proteins such as cytokines that are difficult to detect by untargeted mass spectrometry. Finally, the study was conducted in a low-resource setting with a high burden of neonatal infection and related mortality, and little previous biomarker research conducted.

Nevertheless, several limitations should be acknowledged. First, the small sample size, and particularly the small number of deaths, limits the statistical power of our analysis, largely exploratory, while also reflecting the practical challenges of conducting prospective studies in sick neonates Second, limited sample volume prevented further validation of candidates such as AREG or NEFL with single-protein assays, and only a few selected proteins, such as IL15 and IL12, had been measured in a larger sample set from the same study using a different immunoassay (45). Third, only a small proportion of neonates had culture-confirmed sepsis, preventing analysis of biomarkers for neonatal sepsis diagnosis. However, this reflects the reality of neonatal care in many low-resource settings, where haemoculture-based diagnostics are difficult to implement effectively (63). Fourth, most neonates (95.8%) had received antibiotics before sampling, which may have modified host-response and biomarker levels. Finally, all participants had an indication for lumbar puncture, likely enriching the cohort for suspected neurological involvement, and our findings, particularly regarding NEFL prognostic value, may not extrapolate to wider cohorts of neonates with suspected infection.

Despite these limitations, our findings support the concept that objective host-response biomarkers could complement existing symptom-based clinical algorithms to improve prognostic assessment in neonates with suspected severe infection. Integrating them into the initial assessment could support decisions on referral, monitoring and critical care, particularly where diagnostic capacity is limited. Validation in large independent cohorts is needed to establish their clinical utility and incremental value over current practice. Longitudinal studies could assess whether biomarker trajectories add prognostic information or reflect treatment response, particularly for neuronal injury markers such as NEFL, whose persistence could relate to long-term neurological sequelae. Finally, the strong performance of serum biomarkers supports the development of rapid, simple blood-based assays requiring very small volumes, suitable for facilities without laboratory infrastructure.

In conclusion, our findings identify serum immune response and neuronal injury proteins as promising biomarkers for early prognostic stratification in neonates with suspected severe infection, supporting the development of novel, objective, and robust tools to improve risk assessment in low-resource settings.

## Supporting information

All Supplementary Tables and Figures

## Data Availability

All data produced in the present study are available upon reasonable request to the authors

## CRediT authorship contribution statement

**Chaymae El Abbass:** Conceptualization, Data curation, Formal analysis, Investigation, Methodology, Visualization, Writing – original draft, Writing – review & editing. **Dan Ouchi:** Data curation, Formal analysis, Methodology, Visualization, Writing – original draft, Writing – review & editing. **Pasquale Pellegrini:** Data curation, Formal analysis, Methodology, Visualization, Writing – original draft, Writing – review & editing. **Ilham Elouardighi:** Investigation, Writing – review & editing. **Imane Zizi:** Investigation, Writing – review & editing. **Najat Amalik:** Investigation, Writing – review & editing. **Lamya El Laziji:** Investigation, Writing – review & editing. **Sobha El Ftouh:** Investigation, Writing – review & editing. **Rachid Babi:** Investigation, Writing – review & editing. **Khalid Bounagua:** Investigation, Writing – review & editing. **Nouhayla Bouali:** Writing – review & editing. **Sara Ajanovic:** Conceptualization, Data curation, Writing – review & editing. **Sara Arias:** Conceptualization, Funding acquisition, Investigation, Project administration, Writing – review & editing. **Cristina Garcia-Mauriño:** Writing – review & editing. **Fio Vialard:** Writing – review & editing. **David Torres-Fernandez:** Writing – review & editing. **Pere Millat-Martinez:** Writing – review & editing. **Andrea Alemany:** Data curation, Writing – review & editing. **Rosauro Varo:** Writing – review & editing. **Alfons Jiménez:** Investigation, Writing – review & editing. **Marta Vidal:** Investigation, Writing – review & editing. **Ruth Aguilar:** Investigation, Writing – review & editing. **Gemma Moncunill:** Investigation, Writing – review & editing. **Carlota Dobaño:** Investigation, Supervision, Writing – review & editing. **Houssain Tligui:** Conceptualization, Investigation, Writing – review & editing. **Quique Bassat:** Conceptualization, Formal analysis, Funding acquisition, Methodology, Project administration, Supervision, Writing – review & editing. **Amina Barkat:** Conceptualization, Funding acquisition, Investigation, Project administration, Supervision, Writing – review & editing. **Bàrbara Baro:** Conceptualization, Formal analysis, Funding acquisition, Methodology, Project administration, 19 Supervision, Visualization, Writing – original draft, Writing – review & editing. All authors have read and approved the final manuscript.

## Data sharing statement

Individual participant data that underlie the results reported in this article, after de-identification (text, tables, figures, and appendices) are available from the corresponding author on reasonable request.

## Acknowledgements

We thank all the participants, parents, and guardians who agreed to volunteer for the UNITED-Meningitis study; all the investigational site members involved in the study, and the personnel from the National Reference Centre for Neonatology and Nutrition and Research Laboratory of the Children’s Hospital, Ibn Sina University Hospital Centre in Rabat, and Barcelona Institute for Global Health for their support and contributions. ISGlobal acknowledges support from the grant CEX2023-0001290-S funded by MCIN/AEI/10.13039/501100011033, and support from the Generalitat de Catalunya through the CERCA Program. CISM is supported by the Government of Mozambique and the Spanish Agency for International Development (AECID).

## Declaration of generative AI and AI-assisted technologies in the manuscript preparation process

During the preparation of this work, the authors used Claude (Anthropic) to support language editing and to check consistency between the text, tables and figures. After using this tool, the authors reviewed and edited the content as needed and take full responsibility for the content of the published article.

