## Supplementary material for "Targeted proteomics uncovers biological processes and prognostic biomarkers for mortality in Moroccan newborns and young infants with suspected severe infection": All Supplementary Tables and Figures

**Supplementary Table 1. Proteins excluded from downstream analyses in serum and cerebrospinal fluid based on number of non-detected samples**

| **Protein** | **Total^a^**  **ND (%)** | **Deceased^a^**  **ND (%)** | **Alive^a^**  **ND (%)** | **p-value^b^** | **FDR p-value^c^** |
| --- | --- | --- | --- | --- | --- |
| **Serum (n = 88; 5 proteins excluded)** | | | | | |
| EPHA10 | 44 (50.0) | 4 (44.4) | 40 (50.6) | 1.000 | 1.000 |
| ARNT | 42 (47.7) | 1 (11.1) | 41 (51.9) | 0.031 | 0.078 |
| EIF5A | 38 (43.2) | 1 (11.1) | 37 (46.8) | 0.072 | 0.120 |
| FUT8 | 30 (34.1) | 2 (22.2) | 28 (35.4) | 0.712 | 0.890 |
| Beta-NGF | 28 (31.8) | 6 (66.7) | 22 (27.8) | 0.027 | 0.078 |
| **CSF (n = 89; 64 proteins excluded)** | | | | | |
| KIR2DL3 | 89 (100.0) | 9 (100.0) | 80 (100.0) | 1.000 | 1.000 |
| Beta-NGF | 88 (98.9) | 9 (100.0) | 79 (98.8) | 1.000 | 1.000 |
| FUT8 | 87 (97.8) | 9 (100.0) | 78 (97.5) | 1.000 | 1.000 |
| PRTFDC1 | 87 (97.8) | 8 (88.9) | 79 (98.8) | 0.193 | 0.999 |
| AOC1 | 86 (96.6) | 9 (100.0) | 77 (96.2) | 1.000 | 1.000 |
| ARNT | 85 (95.5) | 9 (100.0) | 76 (95.0) | 1.000 | 1.000 |
| FCRL3 | 85 (95.5) | 8 (88.9) | 77 (96.2) | 0.352 | 0.999 |
| HSD11B1 | 85 (95.5) | 8 (88.9) | 77 (96.2) | 0.352 | 0.999 |
| UBE2F | 85 (95.5) | 8 (88.9) | 77 (96.2) | 0.352 | 0.999 |
| ITGA6 | 84 (94.4) | 8 (88.9) | 76 (95.0) | 0.421 | 0.999 |
| PRKCQ | 84 (94.4) | 8 (88.9) | 76 (95.0) | 0.421 | 0.999 |
| SH2B3 | 84 (94.4) | 8 (88.9) | 76 (95.0) | 0.421 | 0.999 |
| NFATC3 | 82 (92.1) | 8 (88.9) | 74 (92.5) | 0.539 | 0.999 |
| FXYD5 | 81 (91.0) | 8 (88.9) | 73 (91.2) | 0.590 | 0.999 |
| ANXA10 | 80 (89.9) | 5 (55.6) | 75 (93.8) | 0.005 | 0.248 |
| DAPP1 | 80 (89.9) | 9 (100.0) | 71 (88.8) | 0.590 | 0.999 |
| FCRL6 | 80 (89.9) | 7 (77.8) | 73 (91.2) | 0.225 | 0.999 |
| MASP1 | 79 (88.8) | 7 (77.8) | 72 (90.0) | 0.266 | 0.999 |
| CLEC4G | 78 (87.6) | 7 (77.8) | 71 (88.8) | 0.307 | 0.999 |
| ITGA11 | 77 (86.5) | 8 (88.9) | 69 (86.2) | 1.000 | 1.000 |
| IL5 | 76 (85.4) | 8 (88.9) | 68 (85.0) | 1.000 | 1.000 |
| LAG3 | 76 (85.4) | 7 (77.8) | 69 (86.2) | 0.614 | 0.999 |
| TANK | 76 (85.4) | 8 (88.9) | 68 (85.0) | 1.000 | 1.000 |
| CEACAM3 | 75 (84.3) | 7 (77.8) | 68 (85.0) | 0.628 | 0.999 |
| FcRL2 | 75 (84.3) | 7 (77.8) | 68 (85.0) | 0.628 | 0.999 |
| CCL27 | 74 (83.1) | 7 (77.8) | 67 (83.8) | 0.644 | 0.999 |
| HSP90B1 | 74 (83.1) | 7 (77.8) | 67 (83.8) | 0.644 | 0.999 |
| CXCL12 | 73 (82.0) | 8 (88.9) | 65 (81.2) | 1.000 | 1.000 |
| KLB | 72 (80.9) | 5 (55.6) | 67 (83.8) | 0.064 | 0.999 |
| PADI2 | 72 (80.9) | 8 (88.9) | 64 (80.0) | 1.000 | 1.000 |
| KPNA1 | 71 (79.8) | 8 (88.9) | 63 (78.8) | 0.680 | 0.999 |
| CLEC4C | 70 (78.7) | 8 (88.9) | 62 (77.5) | 0.677 | 0.999 |
| DGKZ | 68 (76.4) | 5 (55.6) | 63 (78.8) | 0.206 | 0.999 |
| IKZF2 | 68 (76.4) | 6 (66.7) | 62 (77.5) | 0.435 | 0.999 |
| JUN | 67 (75.3) | 5 (55.6) | 62 (77.5) | 0.216 | 0.999 |
| VSTM1 | 67 (75.3) | 7 (77.8) | 60 (75.0) | 1.000 | 1.000 |
| DUSP3 | 66 (74.2) | 6 (66.7) | 60 (75.0) | 0.690 | 0.999 |
| CTF1 | 65 (73.0) | 6 (66.7) | 59 (73.8) | 0.698 | 0.999 |
| GBP2 | 65 (73.0) | 5 (55.6) | 60 (75.0) | 0.244 | 0.999 |
| IL12RB1 | 64 (71.9) | 5 (55.6) | 59 (73.8) | 0.261 | 0.999 |
| IL10 | 62 (69.7) | 5 (55.6) | 57 (71.2) | 0.446 | 0.999 |
| CLEC6A | 61 (68.5) | 6 (66.7) | 55 (68.8) | 1.000 | 1.000 |
| CARHSP1 | 60 (67.4) | 6 (66.7) | 54 (67.5) | 1.000 | 1.000 |
| ITGB6 | 57 (64.0) | 4 (44.4) | 53 (66.2) | 0.274 | 0.999 |
| BIRC2 | 56 (62.9) | 2 (22.2) | 54 (67.5) | 0.012 | 0.248 |
| CLEC10A | 49 (55.1) | 5 (55.6) | 44 (55.0) | 1.000 | 1.000 |
| ZBTB16 | 49 (55.1) | 4 (44.4) | 45 (56.2) | 0.726 | 0.999 |
| GDNF | 48 (53.9) | 4 (44.4) | 44 (55.0) | 0.727 | 0.999 |
| CETN2 | 47 (52.8) | 4 (44.4) | 43 (53.8) | 0.730 | 0.999 |
| NF2 | 47 (52.8) | 7 (77.8) | 40 (50.0) | 0.163 | 0.999 |
| RNF31 | 47 (52.8) | 6 (66.7) | 41 (51.2) | 0.491 | 0.999 |
| DPEP1 | 46 (51.7) | 3 (33.3) | 43 (53.8) | 0.305 | 0.999 |
| SIT1 | 46 (51.7) | 4 (44.4) | 42 (52.5) | 0.734 | 0.999 |
| EIF5A | 42 (47.2) | 4 (44.4) | 38 (47.5) | 1.000 | 1.000 |
| EREG | 42 (47.2) | 3 (33.3) | 39 (48.8) | 0.491 | 0.999 |
| SH2D1A | 41 (46.1) | 4 (44.4) | 37 (46.2) | 1.000 | 1.000 |
| RPS6KB1 | 40 (44.9) | 5 (55.6) | 35 (43.8) | 0.726 | 0.999 |
| IRAK4 | 38 (42.7) | 4 (44.4) | 34 (42.5) | 1.000 | 1.000 |
| KRT19 | 38 (42.7) | 0 (0.0) | 38 (47.5) | 0.009 | 0.248 |
| DEFB4A | 36 (40.4) | 5 (55.6) | 31 (38.8) | 0.476 | 0.999 |
| PMVK | 33 (37.1) | 5 (55.6) | 28 (35.0) | 0.283 | 0.999 |
| IL32 | 30 (33.7) | 2 (22.2) | 28 (35.0) | 0.712 | 0.999 |
| PAEP | 29 (32.6) | 2 (22.2) | 27 (33.8) | 0.712 | 0.999 |
| TRAF2 | 28 (31.5) | 4 (44.4) | 24 (30.0) | 0.454 | 0.999 |

^a^ Number (%) of samples with protein levels below the limit of detection (LOD). Serum: total n = 88, deceased n = 9, alive n = 79. CSF: total n = 89, deceased n = 9, alive n = 80.

^b^ Fisher's exact test comparing the proportion of samples below the LOD between deceased and alive neonates.

^c^ p-values adjusted for multiple testing within each sample type using the Benjamini–Hochberg false discovery rate (FDR).

ND, non-detected; CSF, cerebrospinal fluid; FDR, false discovery rate; LOD, limit of detection. Proteins are listed by Olink assay name, in decreasing order of non-detected values.

**Supplementary Table 2. Differences in protein levels at recruitment between neonates who died and those who survived, in serum and cerebrospinal fluid.**

| **Protein** | **Deceased^a^**  **median [IQR]** | **Alive^a^**  **median [IQR]** | **p-value^b^** | **FDR p-value^c^** |
| --- | --- | --- | --- | --- |
| **Serum (n = 88): 114 of 271 proteins analysed** | | | | |
| DPP10 | 2.81 [2.53, 3.18] | 1.91 [1.64, 2.23] | **0.001** | **0.014** |
| KRT19 | 8.12 [7.57, 8.51] | 5.24 [4.58, 6.10] | **0.001** | **0.014** |
| AREG | 7.06 [5.96, 9.50] | 4.83 [4.26, 5.46] | **0.001** | **0.014** |
| ANXA10 | 1.86 [1.26, 3.14] | 0.09 [-0.39, 0.82] | **0.001** | **0.014** |
| IL15 | 3.40 [2.94, 4.86] | 2.08 [1.53, 2.62] | **0.001** | **0.014** |
| PLA2G10 | 5.70 [5.24, 6.74] | 4.67 [4.20, 5.24] | **0.001** | **0.014** |
| NEFL | 7.54 [7.28, 9.26] | 3.76 [2.83, 5.11] | **0.001** | **0.014** |
| PRTG | 5.73 [5.60, 6.32] | 4.94 [4.54, 5.28] | **0.001** | **0.014** |
| IL12 | 6.74 [6.44, 7.42] | 8.76 [8.23, 9.29] | **0.001** | **0.014** |
| LY75 | 1.14 [0.92, 1.47] | 0.48 [0.29, 0.72] | **0.001** | **0.014** |
| JUN | 3.97 [2.71, 4.26] | 2.09 [1.48, 2.74] | **0.001** | **0.014** |
| IL10 | 6.93 [4.66, 9.02] | 3.90 [3.19, 5.21] | **0.001** | **0.014** |
| PMVK | 4.70 [4.52, 5.57] | 2.15 [1.07, 3.60] | **0.001** | **0.014** |
| KYNU | 5.45 [4.75, 5.85] | 3.87 [3.34, 4.43] | **0.001** | **0.014** |
| ZBTB16 | 6.22 [5.59, 6.69] | 3.46 [2.65, 4.37] | **0.001** | **0.014** |
| PTPN1 | 5.70 [5.28, 5.95] | 4.24 [3.19, 4.91] | **0.001** | **0.014** |
| NDRG1 | 0.96 [0.83, 1.23] | 0.17 [-0.24, 0.48] | **0.001** | **0.014** |
| FGF2 | 3.19 [2.65, 3.35] | 1.34 [0.76, 2.26] | **0.001** | **0.014** |
| DAPP1 | 3.05 [1.91, 3.17] | 1.11 [0.65, 1.75] | **0.001** | **0.014** |
| DSG3 | 5.13 [4.56, 5.64] | 4.21 [3.64, 4.70] | **0.002** | **0.022** |
| BMP-4 | 5.60 [5.23, 6.29] | 4.39 [3.99, 4.85] | **0.002** | **0.022** |
| NEP | 3.65 [3.25, 4.14] | 2.86 [2.46, 3.27] | **0.002** | **0.022** |
| CTSC | 5.44 [5.29, 5.55] | 5.10 [4.62, 5.28] | **0.002** | **0.022** |
| FKBP5 | 7.53 [7.27, 7.71] | 6.58 [5.53, 7.29] | **0.002** | **0.022** |
| TBCB | 9.03 [8.95, 9.46] | 7.26 [5.54, 8.57] | **0.002** | **0.022** |
| ITGB6 | 4.44 [3.73, 4.67] | 3.49 [3.11, 3.89] | **0.003** | **0.023** |
| TREM1 | 4.62 [4.17, 4.76] | 3.58 [3.11, 4.05] | **0.003** | **0.023** |
| CLEC7A | 4.47 [4.35, 4.81] | 3.99 [3.50, 4.46] | **0.003** | **0.023** |
| IFI30 | 6.35 [6.08, 6.79] | 5.49 [4.90, 6.01] | **0.003** | **0.023** |
| PSG1 | 4.18 [1.81, 6.91] | 8.43 [4.91, 9.10] | **0.003** | **0.023** |
| SIGLEC1 | 6.54 [6.44, 6.98] | 5.85 [5.22, 6.39] | **0.003** | **0.023** |
| CD33 | 2.27 [1.84, 2.83] | 1.51 [0.57, 2.02] | **0.003** | **0.023** |
| ICA1 | 2.64 [2.25, 3.10] | 1.38 [0.87, 1.82] | **0.003** | **0.023** |
| SH2B3 | 2.86 [2.45, 3.63] | 1.40 [1.07, 2.51] | **0.003** | **0.023** |
| Siglec-9 | 3.66 [3.46, 3.91] | 3.11 [2.73, 3.46] | **0.003** | **0.023** |
| NBL1 | 2.28 [2.07, 2.48] | 2.74 [2.55, 2.87] | **0.004** | **0.026** |
| EDA2R | 6.47 [6.17, 7.22] | 5.72 [5.23, 6.12] | **0.004** | **0.026** |
| DCBLD2 | 7.24 [6.95, 7.37] | 6.63 [6.22, 6.92] | **0.004** | **0.026** |
| MAD1L1 | 6.39 [5.53, 6.85] | 4.33 [3.17, 5.43] | **0.004** | **0.026** |
| FCAR | 5.10 [3.85, 5.31] | 2.49 [1.53, 3.73] | **0.004** | **0.026** |
| PRKCQ | 1.49 [0.48, 1.81] | 0.10 [-0.28, 0.67] | **0.004** | **0.026** |
| BACH1 | 4.84 [3.72, 5.25] | 3.00 [2.16, 3.97] | **0.005** | **0.032** |
| PIK3AP1 | 6.95 [5.71, 7.89] | 5.12 [3.82, 6.31] | **0.005** | **0.032** |
| PDGF-R-alpha | 6.79 [6.41, 7.09] | 6.18 [5.90, 6.53] | **0.006** | **0.035** |
| IL3RA | 1.29 [0.86, 1.48] | 0.73 [0.49, 1.06] | **0.006** | **0.035** |
| SPRY2 | 1.64 [1.18, 1.89] | 0.91 [0.59, 1.41] | **0.006** | **0.035** |
| GGT5 | 3.77 [3.41, 3.97] | 3.11 [2.88, 3.44] | **0.007** | **0.039** |
| FKBP7 | 1.37 [1.28, 1.91] | 0.80 [0.40, 1.18] | **0.007** | **0.039** |
| FXYD5 | 0.83 [0.08, 1.02] | -0.41 [-0.89, -0.06] | **0.007** | **0.039** |
| IMPA1 | 3.00 [0.77, 3.25] | 1.07 [0.39, 1.44] | **0.008** | **0.04** |
| DPEP1 | 2.12 [1.68, 2.61] | 1.37 [1.13, 1.85] | **0.008** | **0.04** |
| NMNAT1 | 8.64 [7.83, 9.23] | 6.34 [5.02, 7.92] | **0.008** | **0.04** |
| PPP1R9B | 4.61 [3.39, 5.16] | 3.18 [2.49, 4.07] | **0.008** | **0.04** |
| IRAK1 | 3.99 [3.44, 4.56] | 2.69 [1.80, 3.43] | **0.008** | **0.04** |
| HNMT | 12.21 [10.06, 13.77] | 9.69 [9.07, 10.58] | **0.009** | **0.042** |
| MILR1 | 2.72 [2.23, 3.33] | 2.07 [1.75, 2.38] | **0.009** | **0.042** |
| EREG | 2.80 [1.52, 3.59] | 1.22 [0.53, 1.94] | **0.009** | **0.042** |
| DGKZ | 1.90 [0.87, 2.71] | 0.78 [0.49, 1.35] | **0.009** | **0.042** |
| TNFRSF12A | 6.89 [6.71, 7.05] | 6.20 [5.98, 6.67] | **0.01** | **0.046** |
| MATN3 | 13.93 [13.68, 14.07] | 14.17 [13.99, 14.42] | **0.012** | 0.052 |
| Alpha-2-MRAP | 9.03 [8.66, 9.22] | 7.71 [6.88, 8.74] | **0.012** | 0.052 |
| DUSP3 | 0.74 [-0.56, 0.87] | -0.56 [-1.04, -0.28] | **0.012** | 0.052 |
| SRPK2 | 4.72 [3.45, 4.97] | 2.52 [1.63, 3.77] | **0.013** | 0.054 |
| gal-8 | 7.76 [6.89, 8.08] | 6.50 [5.93, 7.41] | **0.013** | 0.054 |
| GDNF | 0.59 [0.48, 0.71] | 0.33 [0.10, 0.51] | **0.013** | 0.054 |
| CXADR | 5.41 [4.86, 5.81] | 4.76 [4.22, 5.20] | **0.015** | 0.058 |
| PRDX1 | 5.73 [3.91, 7.65] | 3.57 [2.55, 5.03] | **0.015** | 0.058 |
| ING1 | 3.16 [1.95, 3.88] | 0.40 [-0.41, 1.95] | **0.015** | 0.058 |
| EGLN1 | 6.07 [4.99, 7.65] | 4.22 [2.59, 5.61] | **0.015** | 0.058 |
| CDH15 | 5.32 [4.51, 5.81] | 6.18 [5.51, 6.74] | **0.015** | 0.058 |
| PRTFDC1 | 2.47 [1.21, 3.44] | 1.26 [0.87, 1.96] | **0.016** | 0.061 |
| ADAM15 | 7.76 [6.74, 8.13] | 6.73 [6.51, 7.12] | **0.017** | 0.062 |
| GPNMB | 6.39 [6.31, 6.58] | 6.21 [5.99, 6.33] | **0.017** | 0.062 |
| LEPR | 5.82 [5.47, 6.13] | 5.27 [4.83, 5.73] | **0.017** | 0.062 |
| MGMT | 7.61 [7.20, 8.01] | 6.56 [5.43, 7.57] | **0.018** | 0.065 |
| PLXNA4 | 3.80 [3.57, 4.50] | 2.96 [2.43, 3.62] | **0.019** | 0.067 |
| CKAP4 | 10.24 [8.87, 10.84] | 8.63 [7.95, 9.78] | **0.02** | 0.067 |
| ABHD14B | 3.74 [3.20, 4.93] | 2.38 [1.28, 3.65] | **0.02** | 0.067 |
| FAM3B | 4.54 [3.90, 5.20] | 5.45 [4.88, 5.86] | **0.02** | 0.067 |
| IL32 | 3.73 [3.21, 4.03] | 2.75 [2.19, 3.17] | **0.02** | 0.067 |
| HCLS1 | 6.83 [6.51, 6.95] | 5.87 [5.07, 6.59] | **0.02** | 0.067 |
| PADI2 | 0.88 [0.66, 1.18] | 0.32 [0.05, 0.65] | **0.021** | 0.069 |
| UNC5C | 4.97 [4.57, 5.11] | 4.49 [4.22, 4.79] | **0.022** | 0.071 |
| IRF9 | 4.04 [3.16, 4.57] | 2.58 [1.65, 3.74] | **0.022** | 0.071 |
| HSP90B1 | -0.03 [-0.18, 0.61] | -0.23 [-0.47, 0.03] | **0.023** | 0.073 |
| CDSN | 5.36 [5.19, 5.71] | 5.01 [4.17, 5.36] | **0.024** | 0.075 |
| MSR1 | 6.37 [6.28, 6.51] | 5.78 [5.36, 6.13] | **0.024** | 0.075 |
| CTF1 | -1.57 [-1.64, -1.47] | -1.83 [-2.04, -1.63] | **0.026** | 0.08 |
| IL6 | 6.11 [5.31, 10.58] | 3.85 [2.95, 5.34] | **0.027** | 0.08 |
| DDR1 | 6.75 [6.72, 6.94] | 6.53 [6.22, 6.74] | **0.027** | 0.08 |
| HMOX2 | 5.38 [4.22, 6.14] | 3.80 [3.20, 5.01] | **0.027** | 0.08 |
| PVR | 8.17 [8.07, 8.38] | 8.01 [7.75, 8.19] | **0.027** | 0.08 |
| CD63 | 6.08 [5.62, 6.36] | 5.54 [5.28, 6.05] | **0.028** | 0.081 |
| KLB | 2.06 [1.24, 2.91] | 1.32 [0.97, 1.72] | **0.028** | 0.081 |
| N2DL-2 | 4.30 [3.98, 4.74] | 3.57 [3.05, 4.07] | **0.029** | 0.081 |
| COL4A3BP | 4.54 [4.18, 4.68] | 3.29 [2.35, 4.12] | **0.029** | 0.081 |
| FHIT | 3.32 [3.06, 3.64] | 2.30 [1.08, 3.14] | **0.029** | 0.081 |
| FLRT2 | 3.75 [3.46, 4.25] | 3.21 [2.90, 3.60] | **0.031** | 0.086 |
| NCAN | 8.11 [7.87, 8.76] | 8.69 [8.46, 8.88] | **0.032** | 0.088 |
| CD28 | 2.45 [2.33, 2.57] | 2.14 [1.84, 2.42] | **0.033** | 0.089 |
| ILKAP | 4.67 [4.26, 5.32] | 3.42 [2.29, 4.54] | **0.033** | 0.089 |
| TRIM5 | 3.34 [3.16, 4.09] | 2.38 [1.61, 3.35] | **0.035** | 0.092 |
| GM-CSF-R-alpha | 5.22 [5.09, 5.54] | 4.58 [4.01, 5.13] | **0.035** | 0.092 |
| GSTP1 | 1.79 [0.57, 3.11] | 0.68 [0.22, 1.39] | **0.036** | 0.093 |
| CRTAM | 4.56 [3.87, 5.03] | 5.15 [4.71, 5.64] | **0.036** | 0.093 |
| CLM-1 | 8.18 [7.52, 8.46] | 7.20 [6.48, 7.93] | **0.041** | 0.103 |
| CCL11 | 6.57 [6.22, 7.09] | 6.06 [5.69, 6.45] | **0.041** | 0.103 |
| DFFA | 8.58 [7.44, 9.35] | 6.96 [5.93, 8.24] | **0.041** | 0.103 |
| TPPP3 | 3.35 [2.15, 4.21] | 1.58 [0.79, 2.70] | **0.044** | 0.109 |
| DPEP2 | 2.22 [1.95, 2.33] | 1.84 [1.60, 2.15] | **0.047** | 0.112 |
| ISLR2 | 5.62 [3.88, 6.43] | 3.96 [3.58, 4.42] | **0.047** | 0.112 |
| PTH1R | 4.06 [3.40, 4.60] | 4.60 [4.24, 4.95] | **0.047** | 0.112 |
| PPP3R1 | 3.83 [2.98, 4.03] | 3.01 [2.37, 3.55] | **0.047** | 0.112 |
| ASGR1 | 3.93 [3.72, 4.40] | 3.43 [3.14, 3.91] | **0.047** | 0.112 |
| Dkk-4 | 3.39 [3.26, 3.79] | 2.59 [1.84, 3.22] | 0.05 | 0.117 |
| PRDX3 | 3.71 [1.87, 3.92] | 1.73 [0.97, 2.90] | 0.05 | 0.117 |
| PRDX5 | 7.48 [7.18, 7.57] | 7.11 [6.48, 7.34] | 0.051 | 0.118 |
| G-CSF | 10.03 [7.39, 12.03] | 6.97 [6.22, 8.54] | 0.055 | 0.126 |
| NTRK3 | 5.19 [5.00, 5.28] | 4.97 [4.73, 5.12] | 0.056 | 0.128 |
| KIF1BP | 3.51 [3.28, 3.60] | 2.60 [1.50, 3.53] | 0.06 | 0.135 |
| CNTNAP2 | 3.19 [2.88, 3.83] | 2.89 [2.42, 3.25] | 0.062 | 0.139 |
| HAGH | 5.12 [3.77, 7.57] | 3.71 [2.11, 5.90] | 0.064 | 0.141 |
| PSME1 | 7.70 [7.16, 8.06] | 6.83 [5.75, 7.57] | 0.064 | 0.141 |
| N-CDase | 0.59 [-0.59, 1.54] | 1.46 [0.86, 2.22] | 0.066 | 0.142 |
| CADM3 | 2.31 [1.41, 2.60] | 1.49 [0.97, 1.94] | 0.066 | 0.142 |
| TN-R | 4.11 [4.03, 4.80] | 3.85 [3.52, 4.24] | 0.066 | 0.142 |
| ADGRB3 | 3.73 [3.69, 4.56] | 3.58 [3.17, 3.94] | 0.07 | 0.149 |
| IRAK4 | 4.81 [3.79, 5.60] | 3.32 [2.31, 4.88] | 0.075 | 0.158 |
| MANF | 7.63 [7.45, 7.75] | 7.39 [6.87, 7.62] | 0.075 | 0.158 |
| CDH17 | 5.32 [3.62, 5.43] | 4.36 [3.55, 4.87] | 0.077 | 0.161 |
| SKR3 | 8.66 [8.05, 9.70] | 8.21 [7.84, 8.53] | 0.079 | 0.161 |
| TRIM21 | 6.51 [5.58, 8.30] | 4.87 [4.03, 6.78] | 0.079 | 0.161 |
| PSIP1 | 5.37 [4.66, 5.78] | 4.02 [2.73, 5.46] | 0.079 | 0.161 |
| VSTM1 | 2.24 [1.26, 2.65] | 1.36 [0.79, 2.17] | 0.082 | 0.166 |
| LXN | 6.16 [4.26, 6.67] | 3.03 [1.34, 6.09] | 0.084 | 0.166 |
| CLEC1B | 11.12 [11.06, 11.36] | 10.90 [10.59, 11.24] | 0.084 | 0.166 |
| CD200 | 7.13 [6.21, 7.50] | 6.41 [5.88, 6.72] | 0.086 | 0.166 |
| SCARF2 | 6.86 [6.60, 7.15] | 6.56 [6.27, 6.87] | 0.086 | 0.166 |
| RBKS | 9.78 [8.73, 10.08] | 8.46 [7.56, 9.38] | 0.086 | 0.166 |
| LILRB4 | 3.01 [2.79, 3.40] | 2.50 [2.11, 3.07] | 0.086 | 0.166 |
| CRADD | 6.62 [5.99, 7.45] | 5.43 [3.75, 6.79] | 0.089 | 0.171 |
| IL12RB1 | 1.26 [0.82, 1.55] | 1.52 [1.20, 1.86] | 0.092 | 0.174 |
| CETN2 | 3.32 [2.44, 5.11] | 2.33 [1.26, 3.15] | 0.092 | 0.174 |
| HEXIM1 | 7.31 [6.04, 7.55] | 6.20 [5.07, 7.29] | 0.094 | 0.177 |
| LAYN | 7.06 [6.78, 8.44] | 6.72 [6.21, 7.25] | 0.106 | 0.197 |
| ITM2A | 2.35 [2.01, 2.93] | 2.97 [2.35, 3.33] | 0.106 | 0.197 |
| FCRL6 | 0.40 [0.00, 1.07] | 0.76 [0.47, 1.19] | 0.115 | 0.211 |
| NAA10 | 6.00 [5.51, 6.27] | 4.90 [3.79, 6.10] | 0.115 | 0.211 |
| CEACAM3 | -1.24 [-1.37, -1.16] | -1.46 [-1.78, -1.02] | 0.118 | 0.213 |
| PFDN2 | 0.77 [0.11, 2.00] | 0.06 [-0.57, 0.94] | 0.118 | 0.213 |
| SRP14 | 7.48 [6.92, 7.76] | 6.90 [5.89, 7.46] | 0.121 | 0.216 |
| GBP2 | 0.03 [-0.23, 0.28] | -0.18 [-0.34, 0.01] | 0.121 | 0.216 |
| NRP2 | 7.23 [7.09, 7.40] | 7.39 [7.30, 7.54] | 0.135 | 0.238 |
| FcRL2 | 2.44 [2.03, 2.72] | 2.05 [1.67, 2.37] | 0.135 | 0.238 |
| GCP5 | 4.87 [4.08, 6.10] | 4.30 [3.82, 4.87] | 0.139 | 0.241 |
| PLXNB1 | 2.30 [0.94, 2.62] | 1.22 [0.83, 1.93] | 0.139 | 0.241 |
| GDF-8 | 1.10 [0.21, 1.63] | 1.71 [1.12, 2.48] | 0.142 | 0.242 |
| PLXNB3 | 2.81 [2.29, 3.71] | 2.25 [1.88, 2.68] | 0.142 | 0.242 |
| DDX58 | 6.23 [4.75, 6.73] | 5.02 [3.66, 6.09] | 0.142 | 0.242 |
| CXCL12 | -0.22 [-0.38, 0.13] | 0.10 [-0.14, 0.36] | 0.146 | 0.247 |
| TMPRSS5 | 2.74 [2.39, 3.29] | 2.49 [2.23, 2.87] | 0.15 | 0.251 |
| NPM1 | 8.48 [7.72, 8.59] | 7.80 [7.04, 8.48] | 0.15 | 0.251 |
| VWC2 | 3.97 [3.66, 4.20] | 4.56 [3.95, 4.98] | 0.152 | 0.253 |
| CLEC4D | 6.41 [4.86, 6.97] | 5.62 [4.77, 6.54] | 0.154 | 0.254 |
| CLEC4A | 3.32 [2.98, 4.14] | 3.02 [2.56, 3.60] | 0.158 | 0.258 |
| GALNT3 | 2.52 [2.27, 2.73] | 2.32 [1.92, 2.62] | 0.158 | 0.258 |
| NFATC3 | 1.19 [0.42, 2.59] | 0.51 [-0.08, 1.30] | 0.175 | 0.284 |
| NF2 | 3.26 [2.07, 4.19] | 1.77 [0.57, 3.58] | 0.179 | 0.289 |
| SCARA5 | 6.36 [5.52, 6.70] | 6.58 [6.23, 6.83] | 0.188 | 0.3 |
| TRAF2 | 4.69 [3.90, 4.82] | 3.56 [2.58, 5.05] | 0.188 | 0.3 |
| CD38 | 3.83 [3.49, 4.57] | 3.57 [3.01, 4.17] | 0.203 | 0.322 |
| TPSAB1 | 6.25 [5.66, 6.78] | 5.89 [5.36, 6.34] | 0.218 | 0.343 |
| CLEC4C | 1.71 [0.64, 3.61] | 2.45 [1.75, 3.08] | 0.223 | 0.347 |
| SPOCK1 | 2.85 [1.73, 3.74] | 1.93 [1.63, 2.24] | 0.223 | 0.347 |
| PHOSPHO1 | 1.20 [1.07, 1.79] | 1.05 [0.62, 1.62] | 0.228 | 0.349 |
| BST2 | 5.76 [4.82, 6.16] | 4.91 [4.48, 5.66] | 0.228 | 0.349 |
| LAMP3 | 5.09 [4.91, 6.28] | 4.90 [4.35, 5.74] | 0.228 | 0.349 |
| UBE2F | -0.90 [-0.96, -0.74] | -1.06 [-1.22, -0.80] | 0.229 | 0.349 |
| SMPD1 | 4.81 [4.60, 5.38] | 5.37 [4.92, 5.74] | 0.234 | 0.352 |
| WWP2 | 5.13 [4.76, 5.28] | 4.96 [4.32, 5.41] | 0.234 | 0.352 |
| LTBP3 | 3.50 [2.22, 4.29] | 3.02 [2.57, 3.35] | 0.239 | 0.356 |
| CPM | 6.86 [6.46, 7.05] | 6.52 [6.24, 6.95] | 0.239 | 0.356 |
| CRIP2 | 5.42 [4.77, 5.92] | 5.01 [4.51, 5.44] | 0.245 | 0.363 |
| TANK | 3.26 [1.46, 3.80] | 2.01 [0.87, 3.71] | 0.25 | 0.368 |
| IL-5R-alpha | -1.70 [-1.84, -1.24] | -1.41 [-1.67, -1.18] | 0.256 | 0.371 |
| SMOC1 | 4.67 [4.07, 5.14] | 4.20 [3.82, 4.62] | 0.256 | 0.371 |
| MAPT | -0.31 [-0.54, 0.56] | -0.45 [-0.68, -0.19] | 0.256 | 0.371 |
| CLEC10A | 2.32 [2.22, 3.03] | 2.77 [2.43, 3.21] | 0.262 | 0.376 |
| ATP6V1F | 1.72 [1.40, 2.00] | 0.75 [-0.08, 1.86] | 0.262 | 0.376 |
| Nr-CAM | 9.62 [9.54, 9.89] | 9.73 [9.65, 9.90] | 0.268 | 0.38 |
| CD200R1 | 4.58 [4.25, 4.88] | 4.33 [4.04, 4.74] | 0.268 | 0.38 |
| CLEC4G | 2.68 [2.23, 3.54] | 2.54 [2.07, 2.80] | 0.274 | 0.385 |
| KPNA1 | 0.68 [0.25, 1.71] | 0.48 [-0.48, 1.49] | 0.274 | 0.385 |
| RPS6KB1 | 2.20 [1.00, 4.17] | 1.54 [-0.14, 3.07] | 0.28 | 0.391 |
| EFNA4 | 4.26 [3.48, 4.86] | 3.77 [3.44, 4.39] | 0.286 | 0.397 |
| IFNL1 | 0.33 [0.01, 0.59] | 0.03 [-0.40, 0.41] | 0.292 | 0.4 |
| AKT1S1 | 5.62 [4.39, 6.05] | 4.78 [3.60, 5.71] | 0.292 | 0.4 |
| IKZF2 | 0.88 [-0.01, 2.42] | 0.39 [-0.28, 1.25] | 0.292 | 0.4 |
| CD83 | 3.07 [2.91, 3.12] | 2.78 [2.42, 3.14] | 0.305 | 0.413 |
| AARSD1 | 5.15 [4.86, 5.70] | 4.52 [3.50, 6.04] | 0.305 | 0.413 |
| CARHSP1 | 1.30 [1.00, 2.66] | 0.77 [-0.27, 2.01] | 0.311 | 0.419 |
| TNFRSF21 | 9.71 [9.67, 9.76] | 9.68 [9.46, 9.85] | 0.318 | 0.42 |
| LAIR-2 | 4.55 [3.11, 4.62] | 3.77 [3.03, 4.21] | 0.318 | 0.42 |
| CNTN5 | 6.97 [6.47, 7.43] | 7.07 [6.91, 7.43] | 0.318 | 0.42 |
| SIT1 | 4.01 [2.55, 4.53] | 3.01 [2.56, 3.71] | 0.318 | 0.42 |
| EZR | 6.28 [6.14, 6.31] | 6.07 [5.72, 6.38] | 0.325 | 0.425 |
| BIRC2 | 1.89 [1.33, 2.41] | 1.43 [0.90, 2.41] | 0.325 | 0.425 |
| KIR2DL3 | -0.07 [-0.16, 0.11] | -0.23 [-0.53, 0.04] | 0.339 | 0.442 |
| RGMB | 4.47 [4.18, 5.31] | 4.45 [4.05, 4.90] | 0.353 | 0.456 |
| DEFB4A | 7.83 [7.21, 7.88] | 7.07 [6.18, 7.88] | 0.353 | 0.456 |
| LAT | 4.55 [3.73, 5.10] | 4.14 [3.35, 4.69] | 0.36 | 0.46 |
| CLEC6A | 3.37 [2.66, 4.13] | 2.88 [2.39, 3.46] | 0.36 | 0.46 |
| ITGA6 | 0.99 [0.80, 1.16] | 0.83 [0.57, 1.09] | 0.382 | 0.486 |
| DRAXIN | 9.62 [9.35, 9.78] | 9.63 [9.43, 10.03] | 0.413 | 0.523 |
| JAM-B | 9.65 [8.94, 10.11] | 9.39 [9.00, 9.85] | 0.42 | 0.525 |
| RNF31 | -1.46 [-1.65, -1.32] | -1.42 [-1.62, -1.19] | 0.42 | 0.525 |
| GLB1 | 3.08 [2.80, 3.32] | 3.02 [2.57, 3.50] | 0.42 | 0.525 |
| WFIKKN1 | 2.85 [2.41, 3.64] | 3.05 [2.61, 3.62] | 0.428 | 0.532 |
| AOC1 | 0.83 [0.50, 1.08] | 1.00 [0.70, 1.41] | 0.434 | 0.537 |
| NXPH1 | -0.40 [-0.97, 0.14] | -0.59 [-0.89, -0.38] | 0.445 | 0.548 |
| ADAM-23 | 3.61 [3.00, 3.76] | 3.29 [2.79, 3.93] | 0.453 | 0.555 |
| FGFR2 | 4.42 [3.92, 4.60] | 4.23 [4.00, 4.54] | 0.461 | 0.56 |
| ECE1 | 1.03 [0.58, 1.09] | 0.67 [0.47, 0.89] | 0.461 | 0.56 |
| SH2D1A | 4.14 [2.06, 5.29] | 3.15 [1.84, 4.72] | 0.47 | 0.564 |
| FCRL3 | 0.02 [-0.09, 0.51] | 0.07 [-0.16, 0.30] | 0.47 | 0.564 |
| CLM-6 | 4.80 [4.60, 4.90] | 4.69 [4.38, 4.96] | 0.47 | 0.564 |
| SNCG | 3.44 [1.94, 5.66] | 2.92 [1.86, 3.89] | 0.487 | 0.579 |
| THY-1 | 9.35 [9.20, 9.56] | 9.40 [9.28, 9.63] | 0.487 | 0.579 |
| RSPO1 | 0.48 [0.01, 1.11] | 0.32 [-0.06, 0.72] | 0.522 | 0.618 |
| ITGA11 | 0.47 [0.15, 0.53] | 0.46 [0.15, 0.84] | 0.546 | 0.641 |
| CCL27 | 3.27 [2.86, 3.44] | 3.30 [3.03, 3.55] | 0.549 | 0.641 |
| NTF4 | 0.91 [0.78, 1.04] | 0.86 [0.53, 1.13] | 0.549 | 0.641 |
| MDGA1 | 1.11 [0.98, 1.56] | 1.21 [0.80, 1.55] | 0.558 | 0.649 |
| CDH6 | 3.99 [3.78, 4.10] | 4.00 [3.81, 4.22] | 0.568 | 0.658 |
| CDH3 | 8.75 [8.67, 9.16] | 8.86 [8.50, 9.12] | 0.586 | 0.673 |
| GDNFR-alpha-3 | 6.59 [6.16, 6.77] | 6.35 [5.96, 6.93] | 0.586 | 0.673 |
| LAG3 | 0.79 [0.57, 0.98] | 0.62 [0.36, 1.08] | 0.635 | 0.723 |
| SMOC2 | 9.15 [8.65, 9.65] | 9.31 [9.01, 9.55] | 0.635 | 0.723 |
| EPHB6 | 6.17 [5.58, 6.96] | 6.36 [5.87, 6.91] | 0.645 | 0.728 |
| DCTN1 | 7.10 [6.76, 7.30] | 6.90 [6.06, 7.53] | 0.645 | 0.728 |
| NCR1 | 2.81 [2.31, 3.38] | 2.94 [2.44, 3.30] | 0.654 | 0.735 |
| PTS | 8.11 [7.17, 9.77] | 8.53 [6.66, 9.51] | 0.685 | 0.767 |
| CLSTN1 | -0.57 [-0.90, 0.13] | -0.36 [-0.55, -0.03] | 0.695 | 0.769 |
| ADAM-22 | 5.53 [4.62, 5.84] | 5.37 [4.73, 5.74] | 0.695 | 0.769 |
| CPA2 | 9.06 [8.28, 9.90] | 8.85 [8.03, 9.40] | 0.695 | 0.769 |
| IFNLR1 | 1.28 [1.03, 1.77] | 1.46 [1.15, 1.83] | 0.715 | 0.788 |
| SFRP1 | 5.17 [2.85, 7.47] | 4.67 [3.75, 5.47] | 0.725 | 0.795 |
| NAAA | 3.86 [2.70, 4.53] | 3.55 [2.82, 4.26] | 0.746 | 0.812 |
| TDGF1 | 3.23 [1.82, 3.32] | 2.64 [1.37, 5.40] | 0.746 | 0.812 |
| BCAN | 3.69 [3.50, 5.10] | 3.85 [3.33, 4.28] | 0.778 | 0.843 |
| SCARB2 | 3.97 [3.43, 4.66] | 3.76 [3.46, 4.30] | 0.788 | 0.847 |
| PAEP | 1.64 [1.09, 1.87] | 1.97 [0.69, 3.19] | 0.788 | 0.847 |
| sFRP-3 | 1.90 [1.34, 2.17] | 1.86 [1.62, 2.15] | 0.799 | 0.856 |
| ROBO2 | 6.92 [6.20, 7.10] | 6.73 [6.40, 6.99] | 0.81 | 0.864 |
| TNFRSF13C | 0.08 [-0.14, 0.41] | 0.02 [-0.29, 0.40] | 0.831 | 0.883 |
| BTN3A2 | 2.29 [2.05, 2.52] | 2.42 [1.90, 2.69] | 0.842 | 0.891 |
| KLRD1 | 5.74 [4.37, 5.97] | 5.30 [4.79, 5.85] | 0.853 | 0.899 |
| GFR-alpha-1 | 6.50 [6.31, 7.48] | 6.81 [6.42, 7.08] | 0.874 | 0.914 |
| HSD11B1 | -0.01 [-0.20, 0.36] | 0.00 [-0.18, 0.14] | 0.874 | 0.914 |
| MASP1 | 1.16 [0.80, 1.36] | 1.05 [0.78, 1.39] | 0.885 | 0.919 |
| CTSS | 10.42 [10.30, 10.96] | 10.49 [10.20, 10.82] | 0.885 | 0.919 |
| EDAR | 1.97 [1.77, 2.49] | 2.10 [1.77, 2.58] | 0.907 | 0.938 |
| NTRK2 | 4.20 [3.86, 4.37] | 4.16 [3.93, 4.31] | 0.918 | 0.946 |
| EIF4G1 | 7.58 [6.85, 7.76] | 7.39 [6.28, 8.00] | 0.94 | 0.961 |
| CD302 | 5.14 [5.02, 5.94] | 5.30 [4.90, 5.89] | 0.94 | 0.961 |
| EIF4B | 6.48 [6.41, 6.83] | 6.56 [5.90, 7.06] | 0.962 | 0.976 |
| GZMA | 7.44 [7.08, 7.68] | 7.45 [6.78, 8.00] | 0.962 | 0.976 |
| KIRREL2 | 2.57 [2.21, 2.89] | 2.62 [2.22, 3.06] | 0.973 | 0.984 |
| IL5 | 0.84 [0.33, 1.03] | 0.71 [0.45, 0.98] | 0.994 | 0.995 |
| STC1 | 5.63 [5.37, 5.98] | 5.71 [5.42, 5.91] | 0.995 | 0.995 |
| RGMA | 8.81 [8.63, 8.90] | 8.83 [8.54, 9.10] | 0.995 | 0.995 |
| **CSF (n = 89): 27 of 212 proteins analysed** | | | | |
| THY-1 | 9.78 [9.74, 9.85] | 9.93 [9.86, 9.97] | **0.001** | 0.212 |
| NEFL | 8.30 [6.82, 11.41] | 6.44 [6.03, 7.14] | **0.006** | 0.353 |
| GM-CSF-R-alpha | 4.81 [4.23, 5.49] | 3.99 [3.22, 4.43] | **0.007** | 0.353 |
| LILRB4 | 3.36 [2.51, 4.06] | 2.23 [1.78, 2.79] | **0.01** | 0.353 |
| IFNL1 | -1.09 [-1.28, -1.00] | -1.40 [-1.64, -1.17] | **0.014** | 0.353 |
| BTN3A2 | 3.16 [2.87, 3.40] | 2.59 [2.13, 2.98] | **0.016** | 0.353 |
| LY75 | -0.31 [-0.68, 0.00] | -0.85 [-0.94, -0.66] | **0.016** | 0.353 |
| BMP-4 | 4.86 [4.34, 5.14] | 4.20 [3.42, 4.51] | **0.017** | 0.353 |
| TNFRSF12A | 6.77 [5.75, 7.28] | 5.35 [4.91, 5.93] | **0.017** | 0.353 |
| NCR1 | 0.35 [-0.24, 0.67] | -0.27 [-0.43, 0.00] | **0.018** | 0.353 |
| GPNMB | 5.53 [4.80, 6.12] | 4.12 [3.50, 4.92] | **0.02** | 0.353 |
| PTH1R | 2.97 [2.80, 3.10] | 2.41 [2.07, 2.62] | **0.02** | 0.353 |
| CRIP2 | 3.18 [2.26, 5.02] | 2.13 [1.68, 2.57] | **0.025** | 0.362 |
| ICA1 | 0.07 [0.01, 2.23] | -0.02 [-0.20, 0.20] | **0.027** | 0.362 |
| ASGR1 | 0.41 [0.31, 0.87] | 0.22 [0.03, 0.38] | **0.03** | 0.362 |
| DPEP2 | -0.27 [-0.47, -0.22] | -0.68 [-0.92, -0.32] | **0.034** | 0.362 |
| CDH17 | -1.46 [-1.64, -1.22] | -1.79 [-1.89, -1.57] | **0.038** | 0.362 |
| NRP2 | 6.61 [6.42, 6.65] | 6.31 [6.11, 6.44] | **0.039** | 0.362 |
| PVR | 4.76 [4.20, 5.18] | 4.16 [3.75, 4.64] | **0.039** | 0.362 |
| TREM1 | 0.89 [-0.48, 3.55] | -0.42 [-0.95, 0.45] | **0.039** | 0.362 |
| CDH15 | 2.91 [2.47, 3.26] | 3.65 [2.96, 4.32] | **0.039** | 0.362 |
| CPM | 3.00 [2.69, 3.19] | 2.69 [2.47, 2.86] | **0.04** | 0.362 |
| ITM2A | 2.88 [2.27, 3.09] | 2.02 [1.63, 2.54] | **0.041** | 0.362 |
| CDSN | 1.12 [0.81, 2.25] | 0.74 [0.24, 1.40] | **0.041** | 0.362 |
| LAMP3 | 0.09 [-0.26, 0.38] | -0.12 [-0.41, 0.06] | **0.045** | 0.377 |
| IL-5R-alpha | -1.70 [-1.77, -1.40] | -1.82 [-2.01, -1.65] | **0.047** | 0.377 |
| BST2 | 1.88 [0.99, 2.42] | 2.35 [1.94, 3.15] | **0.048** | 0.377 |
| FGFR2 | 5.95 [5.64, 6.15] | 6.21 [6.03, 6.39] | 0.06 | 0.439 |
| NEP | 3.28 [3.08, 3.38] | 2.72 [2.33, 3.05] | 0.06 | 0.439 |
| DDX58 | -0.05 [-0.16, 0.19] | 0.58 [0.02, 1.68] | 0.068 | 0.474 |
| CLM-1 | 5.52 [4.70, 6.55] | 4.74 [3.98, 5.24] | 0.075 | 0.474 |
| PSIP1 | 3.87 [1.19, 5.70] | 1.83 [0.90, 3.13] | 0.075 | 0.474 |
| JAM-B | 10.79 [10.67, 10.97] | 10.99 [10.78, 11.09] | 0.079 | 0.474 |
| CD33 | 0.73 [-1.08, 1.51] | -0.36 [-1.06, 0.19] | 0.082 | 0.474 |
| FAM3B | 2.26 [1.38, 3.29] | 1.52 [1.20, 2.18] | 0.082 | 0.474 |
| PSG1 | -0.22 [-0.22, 1.97] | 2.32 [0.39, 3.45] | 0.084 | 0.474 |
| ADAM15 | 4.64 [4.30, 5.42] | 4.32 [4.00, 4.67] | 0.086 | 0.474 |
| CD38 | 5.66 [5.03, 6.40] | 6.11 [5.63, 6.73] | 0.086 | 0.474 |
| NDRG1 | -1.10 [-1.36, -0.51] | -1.32 [-1.50, -0.93] | 0.091 | 0.474 |
| CNTN5 | 6.46 [6.30, 6.66] | 6.89 [6.62, 7.11] | 0.094 | 0.474 |
| CLEC7A | 4.11 [3.15, 4.64] | 3.48 [3.10, 3.91] | 0.097 | 0.474 |
| PLXNB1 | 0.15 [-0.05, 0.55] | -0.08 [-0.30, 0.28] | 0.097 | 0.474 |
| G-CSF | 4.08 [3.13, 5.96] | 1.51 [0.27, 3.88] | 0.1 | 0.474 |
| GDNFR-alpha-3 | 5.52 [4.73, 6.15] | 4.99 [4.65, 5.30] | 0.102 | 0.474 |
| PHOSPHO1 | 0.46 [-0.36, 1.88] | -0.08 [-0.27, 0.19] | 0.102 | 0.474 |
| NMNAT1 | 1.56 [0.96, 4.12] | 3.19 [2.15, 4.36] | 0.105 | 0.474 |
| RSPO1 | -0.77 [-0.93, -0.52] | -1.05 [-1.15, -0.79] | 0.108 | 0.474 |
| Nr-CAM | 10.00 [9.88, 10.07] | 10.07 [10.01, 10.12] | 0.111 | 0.474 |
| MDGA1 | 1.71 [1.27, 2.19] | 2.44 [2.00, 2.97] | 0.111 | 0.474 |
| BCAN | 7.21 [7.00, 7.21] | 7.23 [7.16, 7.27] | 0.114 | 0.474 |
| NTRK2 | 4.80 [4.75, 5.03] | 5.06 [4.85, 5.26] | 0.114 | 0.474 |
| EFNA4 | 2.78 [2.14, 3.28] | 2.33 [2.08, 2.62] | 0.118 | 0.481 |
| DCBLD2 | 3.85 [3.60, 4.06] | 3.58 [3.33, 3.96] | 0.131 | 0.496 |
| CADM3 | 4.54 [4.27, 4.56] | 4.58 [4.48, 4.71] | 0.131 | 0.496 |
| SNCG | 5.04 [4.04, 6.09] | 4.35 [3.70, 4.88] | 0.131 | 0.496 |
| DPP10 | 4.25 [3.98, 4.85] | 4.86 [4.40, 5.13] | 0.131 | 0.496 |
| CNTNAP2 | 7.49 [7.11, 8.05] | 8.08 [7.63, 8.33] | 0.134 | 0.498 |
| TRIM21 | 1.28 [1.04, 2.06] | 2.12 [1.30, 4.13] | 0.149 | 0.527 |
| LEPR | 0.08 [-0.80, 1.28] | -0.45 [-0.88, -0.21] | 0.153 | 0.527 |
| PIK3AP1 | -0.75 [-0.89, 1.46] | 0.55 [-0.51, 2.07] | 0.153 | 0.527 |
| TPPP3 | 1.16 [0.71, 2.06] | 0.86 [0.44, 1.14] | 0.157 | 0.527 |
| HMOX2 | 3.35 [2.24, 4.55] | 2.23 [1.88, 2.94] | 0.161 | 0.527 |
| CD28 | 3.22 [2.32, 3.37] | 2.64 [2.32, 2.86] | 0.161 | 0.527 |
| TBCB | 4.52 [3.24, 9.21] | 3.67 [2.76, 4.83] | 0.165 | 0.527 |
| CDH3 | 6.00 [5.64, 6.23] | 5.78 [5.48, 6.06] | 0.169 | 0.527 |
| PRDX1 | 4.84 [4.54, 5.84] | 5.74 [5.13, 7.58] | 0.169 | 0.527 |
| SRPK2 | 1.98 [0.50, 4.68] | 1.23 [0.72, 2.20] | 0.169 | 0.527 |
| COL4A3BP | 0.49 [-0.49, 0.92] | 0.77 [-0.01, 2.51] | 0.173 | 0.527 |
| LAYN | 7.19 [6.85, 8.65] | 7.03 [6.64, 7.30] | 0.174 | 0.527 |
| MILR1 | 3.68 [3.38, 4.73] | 3.39 [2.85, 3.78] | 0.174 | 0.527 |
| TDGF1 | 1.52 [1.20, 3.36] | 2.77 [1.63, 4.16] | 0.182 | 0.543 |
| SPOCK1 | 5.64 [5.19, 6.11] | 6.05 [5.75, 6.25] | 0.191 | 0.553 |
| gal-8 | 3.48 [2.88, 4.25] | 3.96 [3.40, 5.10] | 0.191 | 0.553 |
| STC1 | 3.78 [2.62, 4.54] | 3.07 [2.11, 3.89] | 0.196 | 0.553 |
| MANF | 2.08 [0.96, 2.79] | 2.43 [2.03, 3.26] | 0.201 | 0.553 |
| ECE1 | -0.18 [-0.53, 0.50] | -0.32 [-0.54, -0.14] | 0.201 | 0.553 |
| KIF1BP | -1.64 [-2.00, -0.85] | -1.15 [-1.70, 0.00] | 0.201 | 0.553 |
| IRF9 | -0.17 [-0.54, 0.54] | 0.27 [-0.25, 1.44] | 0.205 | 0.553 |
| LXN | 0.35 [0.16, 1.05] | 1.14 [0.22, 4.82] | 0.206 | 0.553 |
| KLRD1 | 0.65 [-0.35, 1.94] | 0.00 [-0.31, 0.47] | 0.211 | 0.559 |
| ROBO2 | 6.33 [6.11, 6.64] | 6.81 [6.40, 7.10] | 0.216 | 0.565 |
| SMOC1 | 6.22 [6.11, 6.59] | 6.17 [5.92, 6.30] | 0.236 | 0.603 |
| N2DL-2 | 3.64 [3.20, 4.47] | 4.19 [3.64, 4.59] | 0.236 | 0.603 |
| AARSD1 | 0.27 [-0.61, 0.56] | 0.81 [-0.28, 3.40] | 0.239 | 0.603 |
| sFRP-3 | 4.20 [3.63, 4.37] | 4.30 [4.11, 4.46] | 0.242 | 0.604 |
| Alpha-2-MRAP | 5.11 [4.84, 5.32] | 5.36 [5.06, 5.85] | 0.247 | 0.609 |
| IL15 | 2.23 [0.92, 3.04] | 1.66 [1.20, 2.11] | 0.259 | 0.624 |
| NAAA | -0.97 [-1.31, -0.20] | -0.55 [-0.99, -0.17] | 0.259 | 0.624 |
| SPRY2 | 2.86 [1.44, 3.26] | 1.85 [1.57, 2.29] | 0.264 | 0.629 |
| GLB1 | 0.24 [-0.11, 0.61] | -0.02 [-0.55, 0.48] | 0.27 | 0.636 |
| IFNLR1 | -0.07 [-0.23, 0.20] | -0.18 [-0.40, 0.10] | 0.282 | 0.636 |
| SCARB2 | 5.56 [4.90, 5.72] | 4.99 [4.61, 5.27] | 0.288 | 0.636 |
| EDA2R | 9.01 [8.41, 9.61] | 8.71 [8.28, 9.14] | 0.288 | 0.636 |
| SKR3 | 6.53 [5.96, 7.38] | 6.07 [5.81, 6.54] | 0.288 | 0.636 |
| PSME1 | 2.12 [1.40, 3.32] | 2.45 [1.60, 4.54] | 0.288 | 0.636 |
| NTRK3 | 4.29 [4.19, 4.97] | 4.76 [4.46, 4.94] | 0.288 | 0.636 |
| GZMA | 1.51 [-0.10, 3.14] | 2.26 [1.50, 3.66] | 0.301 | 0.657 |
| DCTN1 | 1.45 [0.66, 2.71] | 2.05 [1.14, 4.29] | 0.307 | 0.657 |
| PLXNB3 | 2.04 [1.48, 2.94] | 2.36 [2.07, 2.73] | 0.307 | 0.657 |
| SIGLEC1 | 4.36 [2.64, 5.31] | 3.61 [3.04, 4.25] | 0.321 | 0.661 |
| IMPA1 | 0.93 [0.37, 1.77] | 0.66 [0.30, 1.04] | 0.321 | 0.661 |
| HAGH | 0.06 [-0.54, 0.94] | 1.29 [-0.19, 3.56] | 0.321 | 0.661 |
| AKT1S1 | 0.65 [-0.43, 1.13] | 1.34 [0.18, 2.84] | 0.321 | 0.661 |
| IL3RA | -0.58 [-0.85, 0.05] | -0.69 [-0.94, -0.48] | 0.327 | 0.667 |
| GGT5 | 1.35 [0.81, 2.28] | 1.16 [0.84, 1.47] | 0.355 | 0.717 |
| EGLN1 | 0.96 [0.59, 3.08] | 0.79 [0.58, 1.16] | 0.361 | 0.722 |
| TNFRSF21 | 9.81 [9.70, 9.92] | 9.85 [9.71, 9.98] | 0.369 | 0.725 |
| CXADR | 8.51 [8.44, 8.72] | 8.65 [8.47, 8.77] | 0.376 | 0.725 |
| FGF2 | -0.02 [-0.38, 0.31] | 0.01 [-0.28, 0.71] | 0.376 | 0.725 |
| NPM1 | 4.75 [3.02, 5.80] | 5.05 [4.16, 6.43] | 0.376 | 0.725 |
| FKBP7 | 0.60 [0.53, 0.89] | 0.55 [0.35, 0.80] | 0.384 | 0.727 |
| SMOC2 | 6.06 [5.66, 7.32] | 6.41 [6.11, 6.66] | 0.384 | 0.727 |
| TNFRSF13C | 0.64 [0.49, 0.73] | 0.46 [0.20, 0.75] | 0.391 | 0.727 |
| IL6 | 3.39 [0.64, 3.59] | 1.33 [0.79, 2.74] | 0.391 | 0.727 |
| PFDN2 | -0.81 [-1.17, 0.48] | -0.80 [-1.27, 0.17] | 0.399 | 0.736 |
| ILKAP | 0.24 [-0.72, 3.39] | 0.05 [-0.47, 0.94] | 0.414 | 0.745 |
| N-CDase | -0.10 [-0.46, 0.22] | -0.20 [-0.38, -0.01] | 0.422 | 0.745 |
| CD200R1 | 1.27 [0.59, 1.96] | 0.88 [0.62, 1.21] | 0.422 | 0.745 |
| IL12 | 3.81 [3.28, 5.73] | 4.27 [4.02, 4.64] | 0.422 | 0.745 |
| Siglec-9 | 3.63 [1.47, 4.08] | 2.52 [2.18, 3.17] | 0.43 | 0.745 |
| FKBP5 | 3.47 [2.26, 4.22] | 2.79 [2.11, 3.91] | 0.43 | 0.745 |
| EDAR | 0.91 [0.71, 1.41] | 0.87 [0.72, 1.05] | 0.43 | 0.745 |
| LAT | -1.44 [-1.76, -1.18] | -1.35 [-1.76, -0.78] | 0.433 | 0.745 |
| EIF4B | 2.36 [1.70, 4.39] | 4.11 [1.78, 5.65] | 0.438 | 0.745 |
| PPP1R9B | 0.92 [0.28, 1.81] | 0.44 [0.21, 1.17] | 0.441 | 0.745 |
| MSR1 | 4.11 [3.08, 6.07] | 3.62 [3.05, 4.51] | 0.446 | 0.745 |
| Dkk-4 | 2.91 [2.77, 3.77] | 2.85 [2.56, 3.29] | 0.446 | 0.745 |
| IRAK1 | 0.37 [-0.07, 1.07] | 0.28 [-0.08, 0.67] | 0.454 | 0.752 |
| DFFA | 2.52 [2.27, 4.64] | 2.53 [2.06, 3.89] | 0.462 | 0.758 |
| HCLS1 | 1.84 [1.84, 3.40] | 2.46 [2.01, 3.49] | 0.477 | 0.758 |
| TMPRSS5 | 4.56 [4.11, 5.25] | 4.39 [4.17, 4.73] | 0.479 | 0.758 |
| CD63 | 0.23 [0.19, 0.83] | 0.75 [0.11, 1.87] | 0.479 | 0.758 |
| IFI30 | 3.66 [1.73, 3.71] | 3.12 [2.46, 3.83] | 0.479 | 0.758 |
| CPA2 | 1.24 [0.93, 2.02] | 1.13 [0.80, 1.65] | 0.488 | 0.758 |
| PLXNA4 | 3.08 [2.89, 3.94] | 3.57 [2.99, 3.90] | 0.488 | 0.758 |
| ADGRB3 | 5.96 [5.56, 6.34] | 6.24 [5.76, 6.46] | 0.488 | 0.758 |
| MAD1L1 | 0.70 [-0.87, 3.69] | 0.48 [-0.26, 1.31] | 0.496 | 0.758 |
| CTSC | 4.52 [4.09, 5.60] | 4.38 [3.88, 5.06] | 0.505 | 0.758 |
| GSTP1 | 0.76 [0.68, 1.83] | 0.85 [0.44, 1.33] | 0.505 | 0.758 |
| RGMB | 6.25 [6.19, 6.44] | 6.41 [6.11, 6.60] | 0.505 | 0.758 |
| TN-R | 5.63 [5.34, 6.31] | 5.96 [5.73, 6.16] | 0.505 | 0.758 |
| ATP6V1F | -1.66 [-1.83, -0.58] | -1.37 [-1.73, 0.10] | 0.508 | 0.758 |
| PRDX5 | 2.70 [2.06, 5.49] | 2.80 [2.05, 4.50] | 0.514 | 0.762 |
| ADAM-22 | 8.94 [8.71, 9.35] | 9.15 [8.42, 9.53] | 0.531 | 0.771 |
| PPP3R1 | 2.38 [1.74, 3.32] | 2.20 [1.82, 2.68] | 0.531 | 0.771 |
| RGMA | 9.43 [9.34, 9.51] | 9.46 [9.24, 9.68] | 0.531 | 0.771 |
| HEXIM1 | 3.49 [2.13, 4.65] | 2.72 [1.82, 4.49] | 0.549 | 0.792 |
| CD83 | 4.11 [3.47, 4.50] | 4.03 [3.66, 4.32] | 0.558 | 0.799 |
| EZR | 4.14 [3.78, 4.94] | 4.04 [3.44, 4.69] | 0.577 | 0.815 |
| EPHB6 | 6.83 [6.19, 7.36] | 7.05 [6.48, 7.55] | 0.577 | 0.815 |
| CLEC4A | 0.10 [-0.62, 1.02] | 0.07 [-0.36, 1.11] | 0.586 | 0.823 |
| NTF4 | 0.47 [0.04, 0.77] | 0.24 [-0.05, 0.56] | 0.596 | 0.826 |
| DSG3 | 0.89 [0.63, 2.00] | 0.90 [0.57, 1.26] | 0.596 | 0.826 |
| TPSAB1 | 1.25 [0.76, 2.11] | 1.47 [0.84, 2.29] | 0.6 | 0.826 |
| NCAN | 8.50 [8.08, 8.56] | 8.32 [8.21, 8.50] | 0.605 | 0.827 |
| CD200 | 10.21 [9.84, 10.45] | 10.36 [10.12, 10.63] | 0.615 | 0.836 |
| KIRREL2 | 1.48 [1.25, 1.98] | 1.74 [1.36, 2.03] | 0.624 | 0.839 |
| PRTG | 3.28 [3.17, 3.82] | 3.44 [2.96, 3.80] | 0.634 | 0.839 |
| DDR1 | 4.94 [4.73, 5.76] | 5.19 [4.91, 5.39] | 0.634 | 0.839 |
| ISLR2 | 8.59 [8.34, 8.76] | 8.56 [8.32, 8.68] | 0.644 | 0.839 |
| FCAR | -0.83 [-1.22, 0.39] | -0.72 [-1.22, 0.36] | 0.649 | 0.839 |
| CD302 | 6.08 [5.56, 6.56] | 6.29 [5.86, 6.70] | 0.653 | 0.839 |
| TRIM5 | -0.45 [-0.55, -0.09] | -0.37 [-0.55, 0.12] | 0.66 | 0.839 |
| GDF-8 | 1.58 [0.60, 2.24] | 1.41 [1.05, 1.82] | 0.663 | 0.839 |
| RBKS | 4.61 [3.60, 5.22] | 4.65 [4.02, 6.41] | 0.663 | 0.839 |
| PTPN1 | 1.22 [0.73, 2.21] | 1.18 [0.70, 1.90] | 0.673 | 0.839 |
| CLEC1B | 1.87 [1.39, 3.20] | 1.68 [0.99, 3.06] | 0.673 | 0.839 |
| HNMT | 7.56 [6.27, 9.15] | 7.41 [6.75, 8.28] | 0.673 | 0.839 |
| NBL1 | 1.56 [1.16, 1.69] | 1.46 [1.24, 1.74] | 0.673 | 0.839 |
| CRADD | -0.41 [-0.55, 1.85] | 0.46 [-0.57, 2.91] | 0.673 | 0.839 |
| FHIT | -0.32 [-0.60, 0.10] | -0.31 [-0.68, 0.57] | 0.683 | 0.847 |
| ABHD14B | -0.15 [-0.90, 0.40] | -0.14 [-0.92, 1.13] | 0.693 | 0.854 |
| PRDX3 | 0.04 [-0.23, 0.30] | -0.03 [-0.26, 0.31] | 0.698 | 0.855 |
| UNC5C | 4.27 [3.72, 4.58] | 4.23 [3.89, 4.42] | 0.703 | 0.857 |
| CKAP4 | 5.84 [5.28, 6.79] | 6.13 [5.45, 7.23] | 0.713 | 0.864 |
| GCP5 | 5.18 [4.94, 5.40] | 5.36 [4.98, 5.63] | 0.734 | 0.884 |
| MGMT | 2.01 [1.52, 3.84] | 1.95 [1.33, 2.71] | 0.749 | 0.897 |
| ING1 | -1.54 [-1.61, -0.28] | -1.37 [-1.60, -0.86] | 0.753 | 0.897 |
| CTSS | 9.26 [8.98, 9.80] | 9.44 [9.04, 9.96] | 0.765 | 0.906 |
| PTS | 4.19 [3.12, 5.54] | 3.69 [3.22, 4.90] | 0.775 | 0.908 |
| SCARA5 | 3.22 [2.98, 3.57] | 3.28 [2.91, 3.90] | 0.775 | 0.908 |
| SMPD1 | 0.67 [0.43, 1.37] | 0.87 [0.44, 1.28] | 0.796 | 0.927 |
| CLEC4D | -0.12 [-0.54, 1.22] | -0.34 [-0.63, 0.73] | 0.801 | 0.928 |
| CLSTN1 | 0.68 [0.41, 0.90] | 0.72 [0.58, 0.82] | 0.817 | 0.931 |
| SCARF2 | 4.17 [3.82, 4.60] | 4.19 [3.82, 4.66] | 0.817 | 0.931 |
| DRAXIN | 10.34 [10.07, 10.37] | 10.21 [9.97, 10.35] | 0.817 | 0.931 |
| NAA10 | 0.59 [-0.16, 1.84] | 0.74 [0.03, 2.35] | 0.822 | 0.932 |
| EIF4G1 | 1.89 [0.37, 3.70] | 2.01 [0.64, 4.59] | 0.838 | 0.94 |
| NXPH1 | 3.77 [3.71, 4.03] | 3.87 [3.69, 4.02] | 0.838 | 0.94 |
| PDGF-R-alpha | 5.67 [5.51, 6.18] | 5.91 [5.51, 6.06] | 0.849 | 0.947 |
| WFIKKN1 | 1.27 [1.05, 1.36] | 1.25 [0.99, 1.52] | 0.86 | 0.95 |
| CCL11 | 1.51 [0.83, 1.94] | 1.35 [0.99, 1.76] | 0.86 | 0.95 |
| LAIR-2 | 4.75 [4.00, 4.84] | 4.61 [4.09, 5.19] | 0.881 | 0.968 |
| FLRT2 | 2.05 [1.91, 3.14] | 2.49 [1.99, 2.85] | 0.892 | 0.975 |
| BACH1 | 0.20 [-0.45, 1.07] | 0.17 [-0.30, 0.88] | 0.903 | 0.977 |
| CRTAM | 0.13 [-0.06, 0.89] | 0.22 [0.03, 0.45] | 0.903 | 0.977 |
| WWP2 | 2.31 [1.48, 2.98] | 2.13 [1.45, 3.15] | 0.913 | 0.983 |
| PLA2G10 | -1.05 [-1.14, -0.81] | -0.87 [-1.22, -0.58] | 0.935 | 0.994 |
| CLM-6 | 4.25 [3.83, 4.84] | 4.35 [4.01, 4.62] | 0.935 | 0.994 |
| GALNT3 | 1.77 [1.67, 1.88] | 1.78 [1.46, 2.06] | 0.956 | 0.994 |
| EPHA10 | 6.01 [5.15, 6.03] | 5.85 [5.47, 6.09] | 0.957 | 0.994 |
| CDH6 | 3.12 [2.63, 3.30] | 3.07 [2.68, 3.35] | 0.957 | 0.994 |
| AREG | 3.05 [2.73, 6.90] | 3.16 [2.76, 3.62] | 0.957 | 0.994 |
| SRP14 | 3.32 [1.87, 5.11] | 3.48 [2.34, 4.85] | 0.967 | 0.994 |
| MAPT | 5.88 [5.77, 6.63] | 6.23 [5.74, 6.73] | 0.967 | 0.994 |
| SFRP1 | 7.49 [6.00, 10.02] | 7.85 [7.14, 8.64] | 0.967 | 0.994 |
| MATN3 | 10.19 [9.76, 10.96] | 10.20 [9.83, 10.87] | 0.978 | 0.994 |
| KYNU | -0.95 [-1.26, 0.80] | -0.89 [-1.26, -0.18] | 0.984 | 0.994 |
| ADAM-23 | 2.81 [2.62, 3.12] | 2.88 [2.64, 3.08] | 0.989 | 0.994 |
| GFR-alpha-1 | 5.54 [5.20, 5.82] | 5.56 [5.34, 5.76] | 0.989 | 0.994 |
| LTBP3 | 2.08 [1.44, 3.24] | 2.19 [1.80, 2.70] | 0.989 | 0.994 |
| VWC2 | 4.83 [4.24, 5.39] | 4.82 [4.44, 5.21] | 1 | 1 |

^a^ Protein levels expressed as normalised protein expression (NPX, log2 scale). Serum: deceased n = 9, alive n = 79. CSF: deceased n = 9, alive n = 80.

^b^ Bivariate analysis (Mann–Whitney U test); unadjusted p-values.

^c^ p-values adjusted for multiple testing within each sample type using the Benjamini–Hochberg false discovery rate (FDR).

CSF, cerebrospinal fluid; FDR, false discovery rate; IQR, interquartile range; NPX, normalised protein expression.

A. **Serum – Immune response panel**

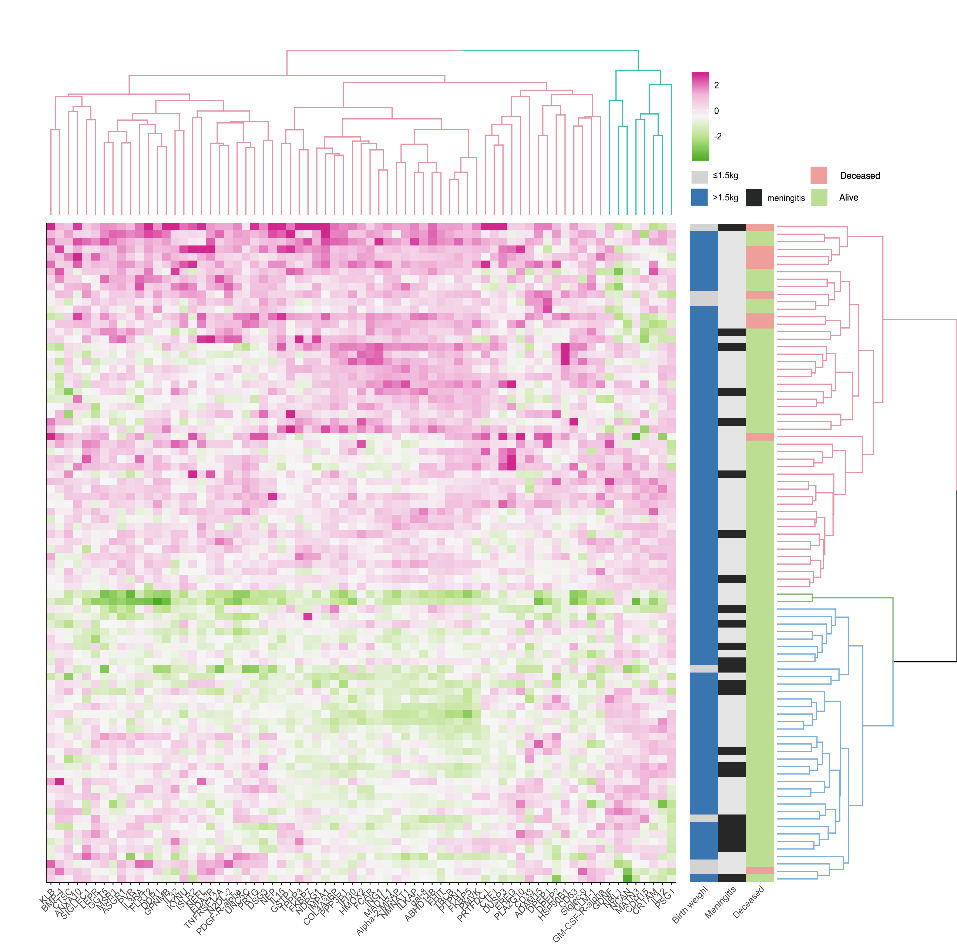

B. **Serum – Neurological panels**

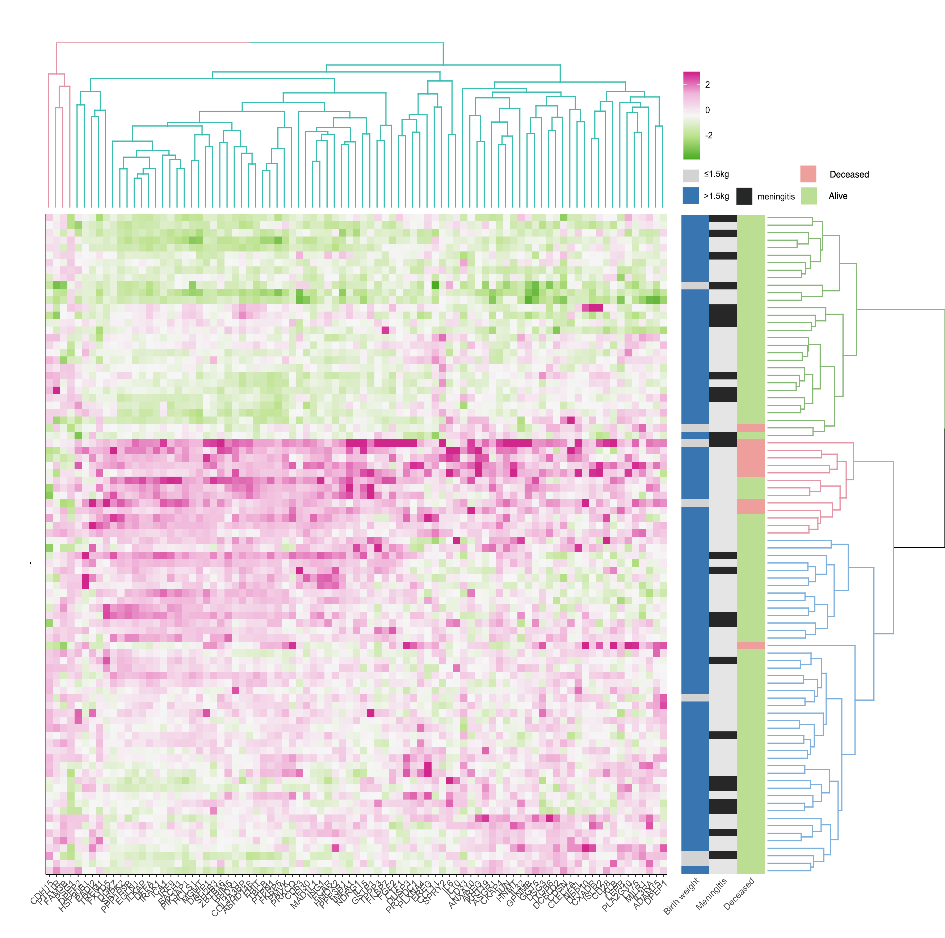

**Supplementary Figure 1. Panel-specific heatmaps of serum proteins associated with outcome.**

Heatmaps of serum proteins differentially expressed between outcome groups (unadjusted p < 0.05) in (A) the immune response panel and (B) the neurological panels. Colours represent relative protein expression, from lower (green) to higher (pink). Annotation bars indicate birth weight (≤1.5 kg or >1.5 kg), meningitis and outcome (deceased or alive). Samples and proteins were ordered by hierarchical clustering.

A. **CSF – Immune response panel**

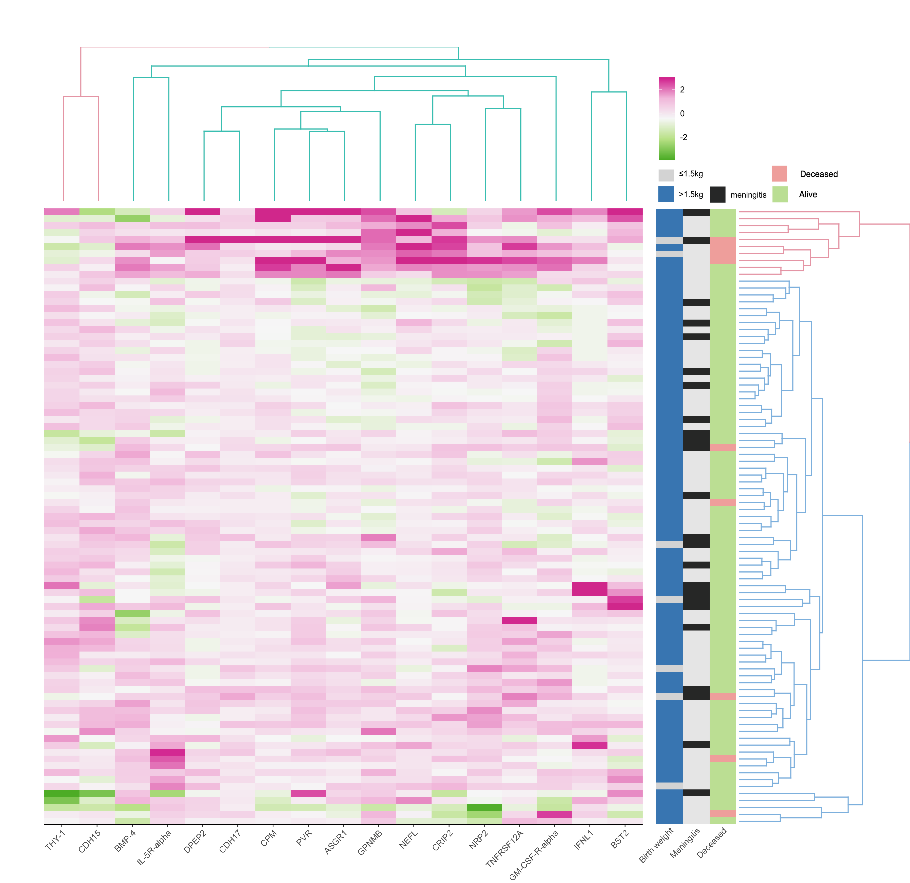

B. **CSF – Neurological panels**

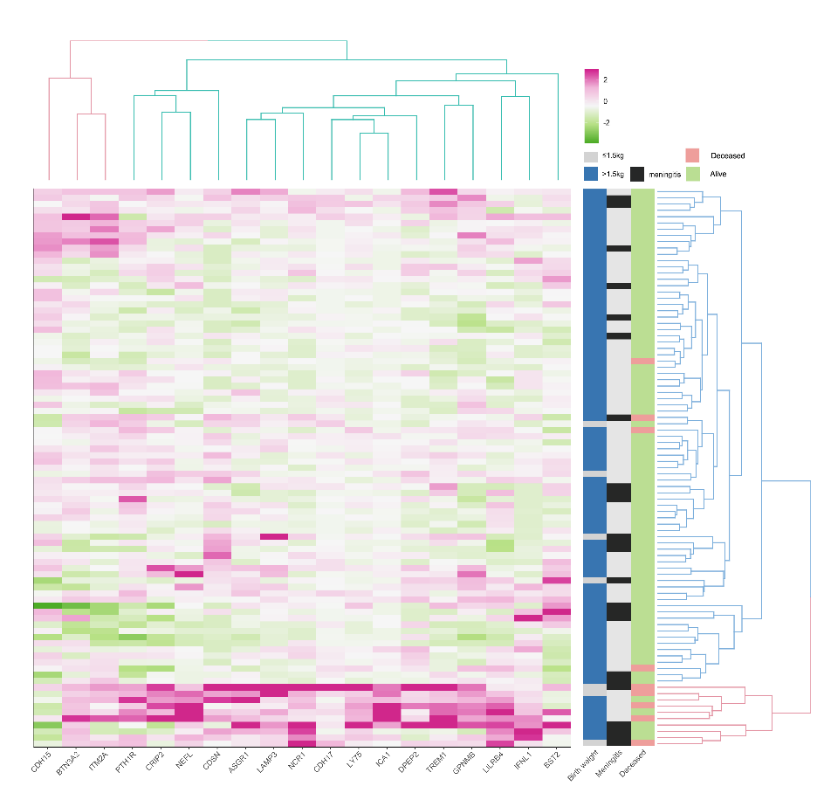

**Supplementary Figure 2. Panel-specific heatmaps of CSF proteins associated with outcome.**

Heatmaps of CSF proteins differentially expressed between outcome groups (unadjusted p < 0.05) in (A) the immune response panel and (B) the neurological panels. Colours represent relative protein expression, from lower (green) to higher (pink). Annotation bars indicate birth weight (≤1.5 kg or >1.5 kg), meningitis and outcome (deceased or alive). Samples and proteins were ordered by hierarchical clustering.
